# Within-family resolution of phthalate mixtures identifies the DEHP metabolite MEHHP as a survey-weighted insulin-resistance signal in US adults

**DOI:** 10.64898/2026.12.17.26370738

**Authors:** Dong Cui, Xiangyu Ma, Jingbin Zhang, Yuan Kong, Hao Yu

**Affiliations:** Department of Endocrinology, General Hospital of Northern Theater Command, Shenyang, Liaoning, China; Department of Orthopedics, General Hospital of Northern Theater Command, Shenyang, Liaoning, China

**Keywords:** phthalates, chemical mixtures, exposure assessment, biomonitoring, insulin resistance, index construction

## Abstract

The DEHP oxidative metabolite MEHHP was positively associated with early insulin resistance in a nationally representative sample of US adults — an association that pooled all-phthalate mixture indices did not detect. In 2,254 non-diabetic adults from the most recent available US national biomonitoring record (NHANES 2011–2018), MEHHP was associated with HOMA-IR in design-based, survey-weighted models (β = 0.055 per log-unit, FDR q = 0.012), with a near-monotonic dose–response and concentration among non-obese adults (P_interaction = 0.007). The association replicated in the non-overlapping 2005–2010 cycles (pooled β = 0.060, I² = 0%), localized to fasting insulin rather than fasting glucose, and converged with insulin-axis perturbation in MEHP-exposed human liver organoids (29/55 matched core targets differentially expressed, OR = 3.70). Within-family mixture analysis offered an explanation for why this signal had been missed: in exploratory unweighted contrasts, the pooled 13-metabolite index was null-to-inverse (ψ = −0.049) whereas the DEHP subset was directionally positive, with MEHHP carrying 90% of the positive weight — a within-family ranking reproduced by directional qgcomp weights, out-of-fold TreeSHAP, and BKMR posterior inclusion probabilities. MEHHP is a priority candidate for early, still-reversible glucose dysregulation; family-resolved indices recover mixture signals that pooled indices obscure.

**Graphical Abstract:** 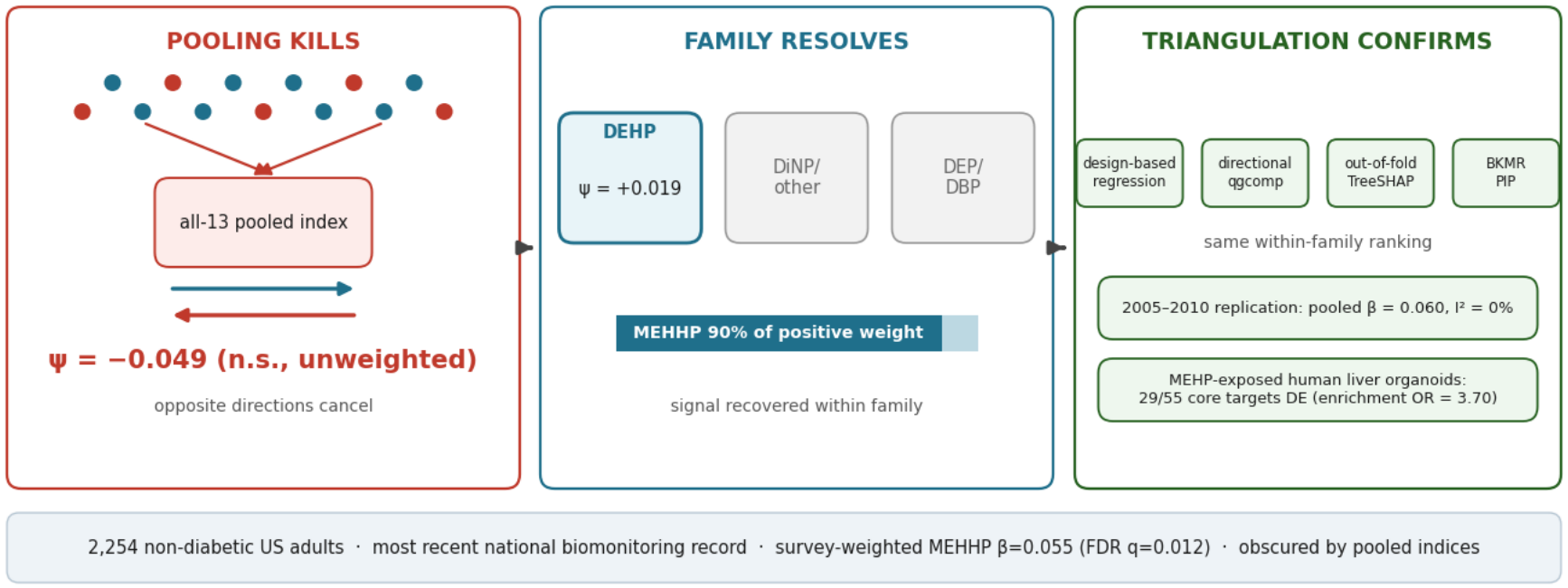

## 1. Introduction

Type 2 diabetes affects over 500 million people; its precursor states — insulin resistance and prediabetes — affect far more while remaining largely reversible [1,2]. Identifying modifiable environmental drivers of *early* glucose dysregulation is therefore a prevention priority. Yet most environmental epidemiology in this field has focused on diagnosed diabetes as the outcome, a stage at which pathophysiology is advanced, confounded by treatment, and no longer representative of the initiating exposures.

Humans are not exposed to single endocrine-disrupting chemicals (EDCs) [3] but to persistent mixtures spanning per- and polyfluoroalkyl substances (PFAS), phenols and parabens, and phthalate metabolites, detectable in the majority of the general population [4,5,6,7]. Single-exposure studies cannot capture this reality, and mixture studies have yielded inconsistent results — particularly for phthalates, where studies pooling all urinary metabolites into a single index frequently report null associations [8,9]. Whether this reflects a true absence of effect or a methodological consequence of combining biologically opposing signals has not been formally examined.

Phthalates, especially di(2-ethylhexyl) phthalate (DEHP), are among the highest-production-volume EDCs [10]. Experimental work shows that DEHP and its metabolites engage nuclear receptors (PPARs, estrogen receptors, PXR), disrupt hepatic glucose and lipid metabolism, and promote oxidative stress and inflammation [11]. Most recently, Liu et al. demonstrated in human liver organoids that the DEHP metabolite MEHP dose-dependently enhances glycolysis and lipid accumulation while suppressing the TCA cycle and pentose phosphate pathway [12]. Population studies have linked urinary phthalate metabolites to insulin resistance and diabetes [13,14].

However, they have rarely distinguished DEHP’s oxidative metabolites (MEHHP, MECPP, MEOHP) — longer half-life, distinct receptor activity [15] — from the parent compound or from the full phthalate mixture, and, to our knowledge, no study has systematically prioritized which member of the DEHP family carries the population-level metabolic signal.

We addressed these gaps in 2,254 non-diabetic adults from NHANES 2011–2018 using a four-tier framework: (i) survey-weighted single-exposure analysis of 27 EDCs across three chemical classes against HOMA-IR; (ii) restricted cubic spline dose–response characterization; (iii) quantile g-computation mixture analysis with directional weights to characterize within-class cancellation; and (iv) computational toxicology prioritization built on experimental bioactivity records (Tox21/ToxCast), pathway enrichment, and validation in a phthalate-exposed human liver organoid transcriptome. We hypothesized that the DEHP oxidative metabolite MEHHP is the leading phthalate candidate for early insulin resistance, and that its molecular targets converge on nuclear receptor and metabolic-inflammatory pathways.

## 2. Methods

### 2.1 Study population

We used data from four NHANES cycles (2011–2012, 2013–2014, 2015–2016, 2017–2018), selected because all three exposure classes of interest (PFAS, phenols/parabens, phthalate metabolites) were measured with consistent analytes across these cycles. NHANES uses a complex, multistage, probability sampling design; all participants provided informed consent and protocols were approved by the NCHS Ethics Review Board. We included adults ≥20 years with fasting plasma glucose and insulin measured in the morning fasting subsample. Diabetes was excluded by five criteria: self-reported physician diagnosis, current insulin use, current oral hypoglycemic use, fasting plasma glucose ≥126 mg/dL, or HbA1c ≥6.5%. Of 2,844 otherwise eligible participants, 590 met at least one criterion and were excluded, yielding 2,254 non-diabetic participants (Fig. S1). Pregnant participants were excluded. Thirty-seven participants reporting "borderline" diabetes were retained in the main analysis and excluded in sensitivity analyses.

### 2.2 Exposure assessment

Urinary phthalate metabolites and phenols/parabens were quantified by HPLC-MS/MS and serum PFAS by online SPE-HPLC-MS/MS under standardized CDC protocols [7,16]. We required analytes measurable across all four cycles with harmonizable variable definitions, yielding 27 exposures: 7 PFAS (PFOA, PFOS, PFHxS, Me-PFOSA-AcOH, PFDA, PFNA, PFUnDA), 7 phenols/parabens (BP-3, bisphenol A, butyl paraben, ethyl paraben, methyl paraben, propyl paraben, triclosan), and 13 phthalate metabolites including four DEHP metabolites (MEHHP, MECPP, MEOHP, MEHP). Values below the limit of detection (LOD) were retained as the NHANES-provided LOD/√2 substitution; comment-code indicators were used to compute detection rates (for MHNCH, which lacks a comment code, detection was derived from the LOD/√2 imputation plateau at 0.28 ng/mL). For PFOA and PFOS, whose variable definitions changed after the 2011–2012 cycle, totals were harmonized as the sum of linear and branched isomers (n-PFOA + Sb-PFOA; n-PFOS + Sm-PFOS) following NHANES guidance, a sum comparable to the totals reported directly in 2011–2012. Analytes with <70% detection in the analytic sample (n=8) were additionally modeled as detected/undetected binary variables in sensitivity analyses. All exposures were natural-log transformed. Urinary creatinine (log-transformed) was included as a covariate to adjust for urine dilution [17].

### 2.3 Outcome definition

The primary outcome was HOMA-IR, calculated as fasting glucose (mg/dL) × fasting insulin (μU/mL)/405 [18] and log-transformed. Secondary outcomes were elevated HOMA-IR (>2.6, an operational threshold within the range of published population cut-offs [19]) and prediabetes (FPG 100–125 mg/dL or HbA1c 5.7–6.4%, per ADA criteria [20]).

### 2.4 Statistical analysis

Single-exposure, spline, and subgroup models accounted for the complex survey design (strata, PSU, and sample weights) following recommended practice for complex survey data [21,22], and all population-level inference in this study rests on these design-based estimates. Because current quantile g-computation implementations do not implement the full complex-survey design (strata and PSU clustering), the mixture layer [23] was fitted on unweighted complete cases and is interpreted strictly as within-sample contrasts (see Limitations). Primary analyses used eight-year environmental-subsample weights constructed by scaling cycle-specific weights following NHANES analytic guidance [21]; fasting-subsample weights in sensitivity analyses yielded nearly identical estimates (Table S4). Covariates included age, sex, race/ethnicity, poverty-income ratio, education, BMI, log-urinary creatinine, and survey cycle; sensitivity models additionally adjusted for smoking status, current alcohol use, and physical activity. The analysis proceeded in seven layers (operational detail in Supplementary Note S2): (1) single-exposure survey-weighted linear (log-HOMA-IR) or logistic (binary outcomes) regression, with Benjamini–Hochberg FDR within chemical class; (2) restricted cubic splines (3 knots at the weighted 10th/50th/90th percentiles) for dose–response of DEHP metabolites; (3) quantile g-computation (quartiles, bootstrap confidence intervals) estimating joint effects and directional weights for the DEHP-metabolite subset (primary), all 13 phthalate metabolites, PFAS, and phenols/parabens, with survey-weighted qgcomp and WQS regression [24] as mixture sensitivity analyses (Tables S9, S10); (4) pre-specified subgroup analyses of MEHHP by sex, obesity (BMI ≥30 kg/m²), age (≥60 years), and prediabetes status, with multiplicative interaction terms tested by Wald tests; (5) independent-cycle replication in NHANES 2005–2010 (no shared participants) under the identical exclusion cascade and covariate set, combined by fixed-effect meta-analysis; (6) a gradient-boosted classifier (LightGBM 4.7 [25]) predicting elevated HOMA-IR under nested cross-validation, with out-of-fold discrimination, calibration, decision-curve analysis, and TreeSHAP [26] attributions (unweighted, within-sample); and (7) E-value quantification of unmeasured confounding [27]. Analyses used R 4.5.2 (survey [22], qgcomp) and Python 3.11 (lightgbm, scikit-learn). Two-sided α=0.05.

### 2.5 Computational toxicology (hypothesis-generating)

For the prioritized DEHP family (DEHP, MEHP, MEHHP, MECPP), we aggregated experimental bioactivity evidence rather than in silico target predictions: active PubChem BioAssay records [28] (largely Tox21/ToxCast [29]) for each compound and, for the two metabolites lacking direct assay data, for structurally similar compounds (2D Tanimoto ≥85%), yielding 929 unique assay records after harmonization to human orthologs. Core targets required ≥2 active records and evidence in ≥3 of the 4 compounds (70 genes); literature-curated DEHP–insulin-resistance targets served as an independent seed set. Pathway enrichment was tested against the assay-covered background (272 genes; KEGG 2021, WikiPathways 2024, MSigDB Hallmark; Benjamini–Hochberg correction) [30], complemented by a Gene Ontology view and a direct-evidence-only sensitivity spectrum (Table S31). Transcriptomic validation used MEHP-treated human liver organoids (GSE293605, n=3 per group [12]; published DESeq2 table [31]) with qualitative replication in MEHP-treated HepG2 cells (GSE160826 [32]); because the organoid compound is MEHP, the hydrolytic precursor of MEHHP, this layer is supportive rather than confirmatory. Three bounding layers compared curated in-vitro potencies (ChEMBL [33]) with population urinary levels as a margin-of-exposure anchor (Table S16), assessed liver cell-type localization in the Human Protein Atlas single-cell consensus [34] (Table S18), and ran a target-level cis-Mendelian-randomization screen — lead cis-eQTLs from GTEx v10 via the eQTL Catalogue [35] (liver; whole blood) against type 2 diabetes (FinnGen R12 [36]) and MAGIC fasting-insulin summary statistics [37] — as a gene-expression prioritization screen, not an exposure-level MR [38] (Tables S17, S24). Full methodological detail and per-layer results are given in Supplementary Note S3.

## 3. Results

### 3.1 Study population

A total of 2,254 non-diabetic adults met the inclusion criteria (560 from 2011–2012, 631 from 2013–2014, 550 from 2015–2016, and 513 from 2017–2018; Fig. S1). Among them, 888 (39.4%) had HOMA-IR >2.6 and 1,244 (55.2%) met ADA criteria for prediabetes. Participants with HOMA-IR >2.6 had higher BMI (weighted mean 32.4 vs 25.9 kg/m²), waist circumference (107.9 vs 91.5 cm), urinary creatinine (143.0 vs 121.9 mg/dL), and prediabetes prevalence (74.4% vs 39.9%), lower poverty–income ratio (2.82 vs 3.10), and differed by race/ethnicity (p<0.001), sex (p=0.028), education (p=0.010), and physical activity (p=0.030), but not by age, smoking, or alcohol use (Table 1). Diabetes exclusion removed 590 of 2,844 otherwise eligible participants; sensitivity analysis excluding 37 participants with self-reported borderline diabetes yielded materially unchanged results (Table S2).

**Table 1.** Baseline characteristics of 2,254 non-diabetic adults by HOMA-IR status (NHANES 2011– 2018).

| **Characteristic** | **Overall (n=2,254)** | **HOMA-IR ≤2.6 (n=1,366)** | **HOMA-IR >2.6 (n=888)** | **P** |
|---|---|---|---|---|
| Age, years, mean (SD) | 46.3 (16.8) | 46.1 (16.9) | 46.6 (16.6) | 0.556 |
| Poverty–income ratio, mean (SD) | 3.0 (1.7) | 3.1 (1.7) | 2.8 (1.6) | 0.006 |
| BMI, kg/m<sup>2</sup>, mean (SD) | 28.4 (6.6) | 25.9 (4.9) | 32.4 (7.1) | <0.001 |
| Waist circumference, cm, mean (SD) | 97.8 (16.2) | 91.5 (12.6) | 107.9 (16.3) | <0.001 |
| Urinary creatinine, mg/dL, mean (SD) | 129.9 (80.7) | 121.9 (78.2) | 143.0 (83.1) | <0.001 |
| Fasting glucose, mg/dL, mean (SD) | 99.0 (9.7) | 96.2 (8.8) | 103.6 (9.3) | <0.001 |
| Fasting insulin, μU/mL, mean (SD) | 11.3 (9.4) | 6.3 (2.3) | 19.4 (10.8) | <0.001 |
| HOMA-IR, mean (SD) | 2.8 (2.5) | 1.5 (0.6) | 5.0 (2.9) | <0.001 |
| Sedentary time, min/day, mean (SD) | 371.6 (198.6) | 367.1 (195.8) | 378.9 (203.1) | 0.180 |
| Alcoholic drinks/day, mean (SD) | 2.6 (2.2) | 2.5 (2.1) | 2.7 (2.2) | 0.154 |
| **Sex, %** |  |  |  | 0.028 |
| Male | 48.7 | 46.1 | 53.2 |  |
| Female | 51.3 | 53.9 | 46.8 |  |
| **Race/ethnicity, %** |  |  |  | <0.001 |
| Mexican American | 6.9 | 5.2 | 9.8 |  |
| Other Hispanic | 6.2 | 5.8 | 6.8 |  |
| Non-Hispanic White | 69.1 | 71.9 | 64.3 |  |
| Non-Hispanic Black | 9.8 | 9.0 | 11.1 |  |
| Non-Hispanic Asian | 4.8 | 5.3 | 4.0 |  |
| Other/multiracial | 3.2 | 2.8 | 3.9 |  |
| **Education, %** |  |  |  | 0.010 |
| <9th grade | 4.3 | 3.9 | 5.1 |  |
| 9–11th grade | 8.5 | 8.3 | 8.8 |  |
| High school/GED | 21.3 | 20.5 | 22.6 |  |
| **Characteristic** | **Overall (n=2,254)** | **HOMA-IR ≤2.6 (n=1,366)** | **HOMA-IR >2.6 (n=888)** | **P** |
| Some college/AA | 33.6 | 31.8 | 36.5 |  |
| College graduate+ | 32.3 | 35.5 | 27.1 |  |
| **Smoking status, %** |  |  |  | 0.514 |
| Never | 57.8 | 59.1 | 55.7 |  |
| Former | 22.4 | 21.7 | 23.6 |  |
| Current | 19.8 | 19.2 | 20.8 |  |
| **Current alcohol use, %** |  |  |  | 0.618 |
| No | 21.2 | 20.7 | 22.2 |  |
| Yes | 78.8 | 79.3 | 77.8 |  |
| **Physically active, %** |  |  |  | 0.030 |
| No | 23.2 | 21.6 | 25.7 |  |
| Yes | 76.8 | 78.4 | 74.3 |  |

*Survey-weighted means (SD) or unweighted n (weighted %); eight-year fasting-subsample weights. P values from survey-weighted models (svyglm for continuous; svychisq for categorical).*

### 3.2 Exposure distributions and detection

Detection rates varied substantially across the 27 analytes (Table S34). Eight analytes had detection below 70% in the analytic sample — urinary butyl paraben (27.9%), mono-isononyl phthalate (30.9%), monocarboxy-isononyl cyclohexane-1,2-dicarboxylate (MHNCH, 40.2%), Me-PFOSA-AcOH (48.1%), ethyl paraben (51.5%), perfluoroundecanoic acid (55.6%), mono(2-ethylhexyl) phthalate (MEHP, 59.0%), and triclosan (66.2%) — and were additionally modeled as detected/undetected in sensitivity analyses. The three DEHP oxidative metabolites had near-complete detection (MEHHP 99.4%, MECPP 99.8%, MEOHP 99.4%), whereas MEHP was detected in 59.0%. Exposure levels shifted markedly across the four cycles within this analytic sample (Table S37): survey-weighted geometric means of all four DEHP-family metabolites declined monotonically (MEHHP 7.59 to 4.57 ng/mL, −39.9%; MEOHP −40.4%; MECPP −45.3%; MEHP −19.7%; ΣDEHP molar sum −41.4%; all P_trend < 0.01), whereas the DINCH substitute marker MHNCH rose 2.5-fold (0.33 to 0.84 ng/mL; P_trend = 2.9×10⁻²⁴).

### 3.3 Single-exposure associations with HOMA-IR

In fully adjusted survey-weighted models, DEHP metabolites showed the most consistent positive associations with log-HOMA-IR: MEHHP (β=0.055 per log-unit, 95% CI 0.025 to 0.086, FDR q=0.012), with MECPP (β=0.039, 95% CI 0.009 to 0.069) and MEOHP (β=0.041, 95% CI 0.008 to 0.075) borderline after FDR correction (both q=0.064). The MEHHP estimate was robust to leaving out each survey cycle (β range 0.034–0.077, all p<0.05; Table S11), to additional adjustment for smoking, alcohol use, and physical activity (β=0.045, p=0.016; Table S5), to a conservative Bonferroni threshold across all 27 analytes (p=9.4×10⁻⁴), and to creatinine-corrected concentrations (β=0.052, p=0.002; Table S15). Secondary binary outcomes were directionally consistent but FDR-non-significant and underpowered relative to the continuous outcome (Table S1). Among the non-DEHP phthalate metabolites, MEP showed an inverse association (β=−0.031, q=0.023) and MCNP a non-significant inverse association (β=−0.042, q=0.106). Phenolic/paraben analytes (notably ethyl paraben, β=−0.038, q=0.002; methyl paraben, q=0.018; and benzophenone-3, q=0.023) and two PFAS (PFDA β=−0.067, PFUnDA β=−0.071; both q=0.024) showed inverse associations [39]; given low-to-moderate detection and the cross-sectional design, these are reported descriptively and not interpreted as protective (Fig. 2). An unmeasured confounder would need risk-ratio associations of at least 1.36-fold with both urinary MEHHP and HOMA-IR, beyond measured covariates, to explain away the continuous association (1.22-fold for the confidence-interval limit; Table S21), and attenuation correction using published reliability ratios (ICC ≈ 0.24–0.36 [40,41]) yields corrected coefficients of ≈0.15–0.23 per log-unit, implying the single-spot estimate is conservative (Table S25). Decomposing HOMA-IR into its components localized the MEHHP signal to insulin rather than glucose (log-fasting insulin β=0.051, FDR q=0.006; log-fasting glucose β=0.004, p=0.22; Table S29), and the molar-sum ΣDEHP index was likewise positively associated (β=0.051 per log-nmol/L, 95% CI 0.017 to 0.084, p=0.005; Table S30), confirming the family signal under the field’s standard aggregate exposure construction.

**Figure 1.**
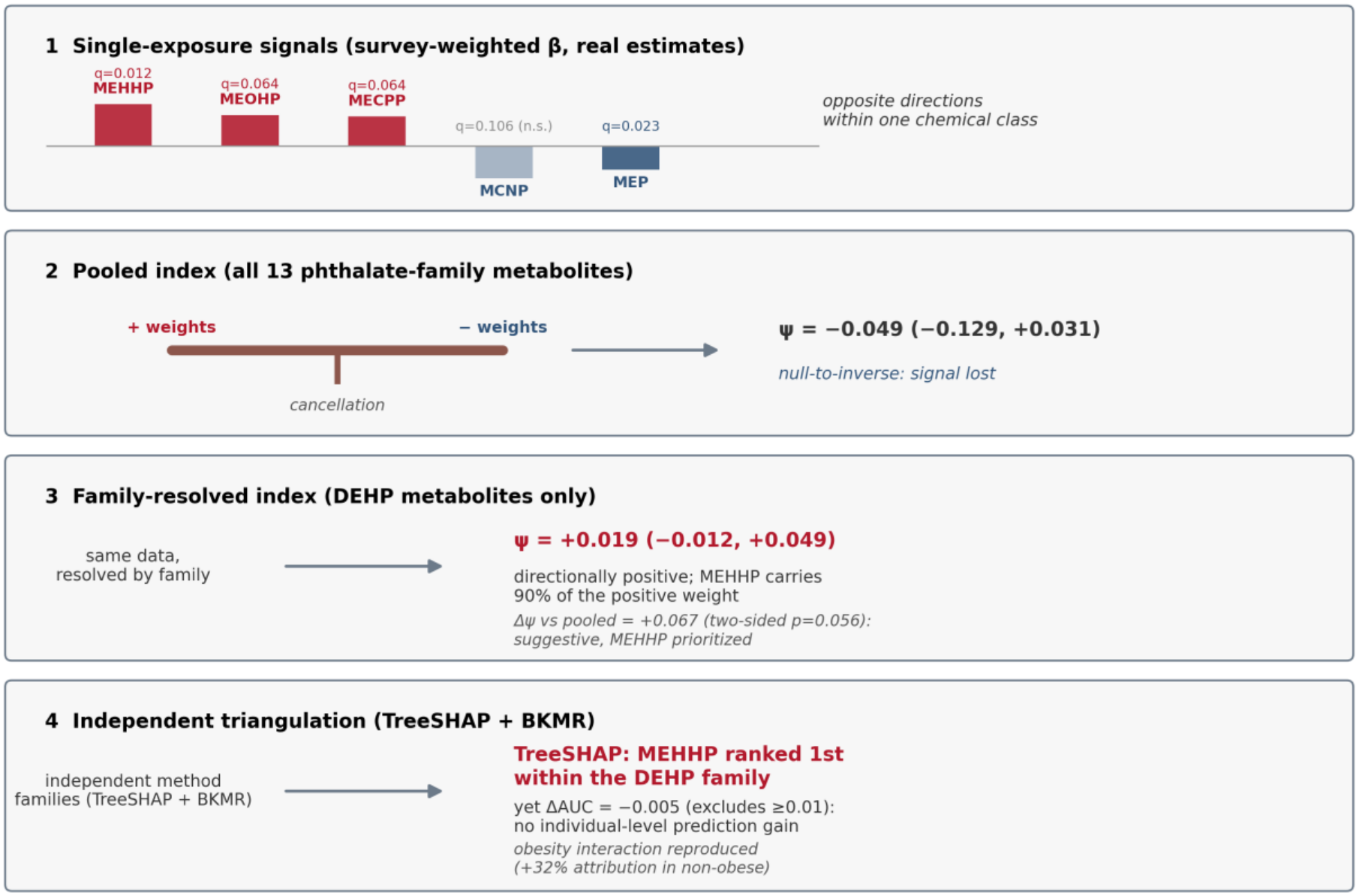
Index construction determines whether a within-class signal is detectable. Schematic synthesis of the study’s central methodological finding using its own estimates. Lane 1: within the phthalate class, single-exposure survey-weighted associations run in opposite directions (oxidative DEHP metabolites positive; MCNP and MEP inverse). Lane 2: pooling all 13 metabolites into one index cancels the signal (ψ = −0.049), while the DEHP-family subset is directionally positive (ψ = +0.019) with MEHHP carrying 90% of the positive weight. Lane 3: the MEHHP ranking is reproduced by four methodologically independent approaches and replicates in the non-overlapping 2005–2010 cycles (I² = 0%). Lane 4: the signal localizes to fasting insulin and converges with MEHP-exposed human liver organoids. Analyses comprise 2,254 non-diabetic adults from 39,156 screened participants (full flow: Fig. S1). Mixture-layer estimates (lanes 2–3) are unweighted within-sample contrasts; survey-weighted qgcomp and weighted-quantile-sum sensitivity analyses yield a directionally concordant DEHP-subset signal (Tables S9–S10).

**Figure 2.**
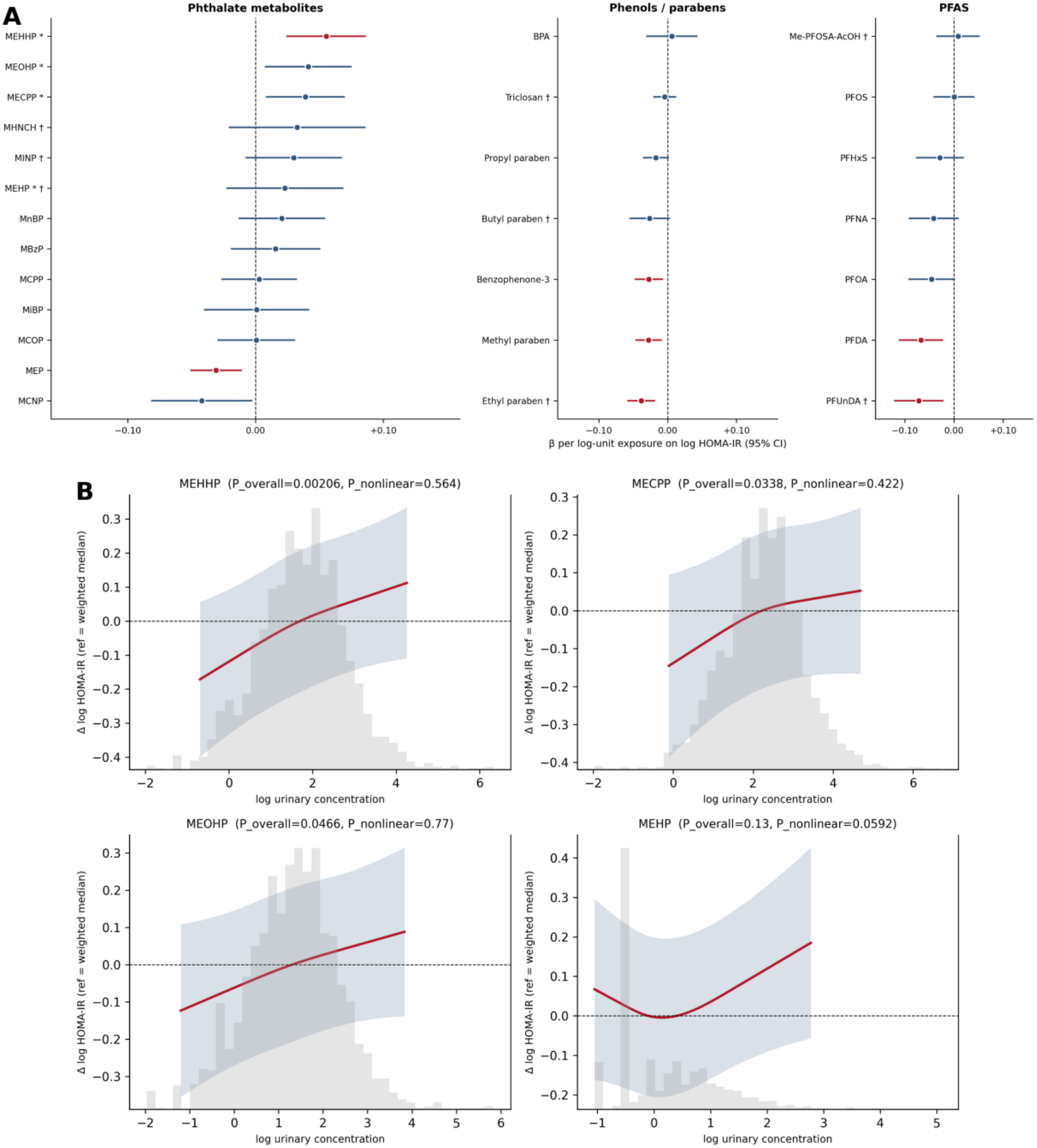
Single-exposure associations of 27 EDCs with log-HOMA-IR and dose–response of DEHP metabolites. (A) Forest plot of survey-weighted linear regression coefficients (β per log-unit increase, 95% CI), faceted by chemical class. Red points denote FDR q<0.05 within class; DEHP metabolites are marked (*) and analytes with <70% detection are marked (†). DEHP oxidative metabolites (MEHHP β=0.055, q=0.012; MECPP β=0.039, q=0.064; MEOHP β=0.041, q=0.064) cluster as positive signals; phenolic/paraben and PFAS inverse signals are reported descriptively (see Limitations). (B) Survey-weighted restricted cubic spline curves (3 knots at weighted 10th/50th/90th percentiles; 95% confidence bands) for the four DEHP metabolites, referenced to the weighted median. MEHHP shows a near-monotonic positive dose–response (P_overall=0.002, P_nonlinear=0.56); MECPP (P_overall=0.034) and MEOHP (P_overall=0.047) show significant positive trends consistent with linearity; MEHP shows no overall association with suggestive non-linearity (P_overall=0.13, P_nonlinear=0.059) and was deprioritized from the mechanism tier.

### 3.4 Dose-response relationships

Restricted cubic splines (3 knots at weighted 10th/50th/90th percentiles) showed a near-monotonic positive dose–response for MEHHP across its exposure range (P_overall=0.002; P_nonlinear=0.56, consistent with a linear trend). MECPP and MEOHP also showed significant positive overall associations (P_overall=0.034 and 0.047, respectively), both consistent with linearity. MEHP showed no overall association (P_overall=0.13) with suggestive non-linearity (P_nonlinear=0.059); given its sub-70% detection and the instability of sparse low-range data, MEHP was retained for sensitivity analyses but deprioritized from the mechanism tier (Fig. 2).

### 3.5 Mixture analysis: directional cancellation and MEHHP prioritization

Quantile g-computation revealed a notable divergence: in the primary unweighted model, the joint effect of all 13 phthalate-family metabolites was null-to-inverse (ψ=−0.049 per simultaneous quartile increase, 95% CI −0.129 to +0.031), because positive associations of DEHP oxidative metabolites were canceled by inverse weights carried mainly by MCNP and the DINCH metabolite MHNCH [42]. Restricting the mixture to DEHP metabolites yielded a positive-in-direction joint estimate (ψ=+0.019, 95% CI −0.012 to +0.049), with MEHHP carrying 90% of the positive directional weight (Fig. 3). Within-family directional weights warrant caution: MEOHP and MEHP carried negative conditional weights despite positive marginal associations, a sign reversal expected under extreme within-family collinearity (Spearman r up to 0.97; Table S26); we therefore read within-family weight signs cautiously and treat the MEHHP dominance as a ranking consistently reproduced across method families, with directional contrasts interpretable only between weakly correlated metabolite families (extended discussion in Supplementary Note S4). A paired bootstrap test of the difference between the DEHP-subset and all-phthalate joint effects was directionally positive but did not reach two-sided significance (Δψ=0.067, 95% CI −0.002 to +0.140, p=0.056; smaller in the weighted version; Table S14), so we treat the directional-cancellation interpretation as suggestive rather than established. The PFAS and phenol/paraben mixtures showed inverse joint effects (ψ=−0.063, 95% CI −0.114 to −0.013; ψ=−0.122, 95% CI −0.193 to −0.051), directionally consistent with their single-exposure signals. Survey-weighted re-estimation yielded concordant results (weighted DEHP-subset ψ=+0.030 with MEHHP carrying all positive weight; weighted WQS β=+0.035, p=0.057; Tables S9–S10), and two post-hoc variants — restricted to the three near-completely detected oxidative DEHP metabolites (Table S27) or to analytes with ≥70% detection (Table S28) — bracketed the result. Bayesian kernel machine regression, relaxing both linearity and directional-homogeneity assumptions, assigned MEHHP the highest posterior inclusion probability (PIP=0.208 vs 0.122–0.153 for the co-metabolites; Table S32) — a methodologically independent prioritization convergent with its dominant qgcomp weight and its top TreeSHAP rank (Table S36). Taken together, this pattern indicates that exposure-index construction can determine whether the DEHP signal is detectable at all: pooled indices attenuate it, whereas family-resolved approaches reveal it [8].

**Figure 3.**
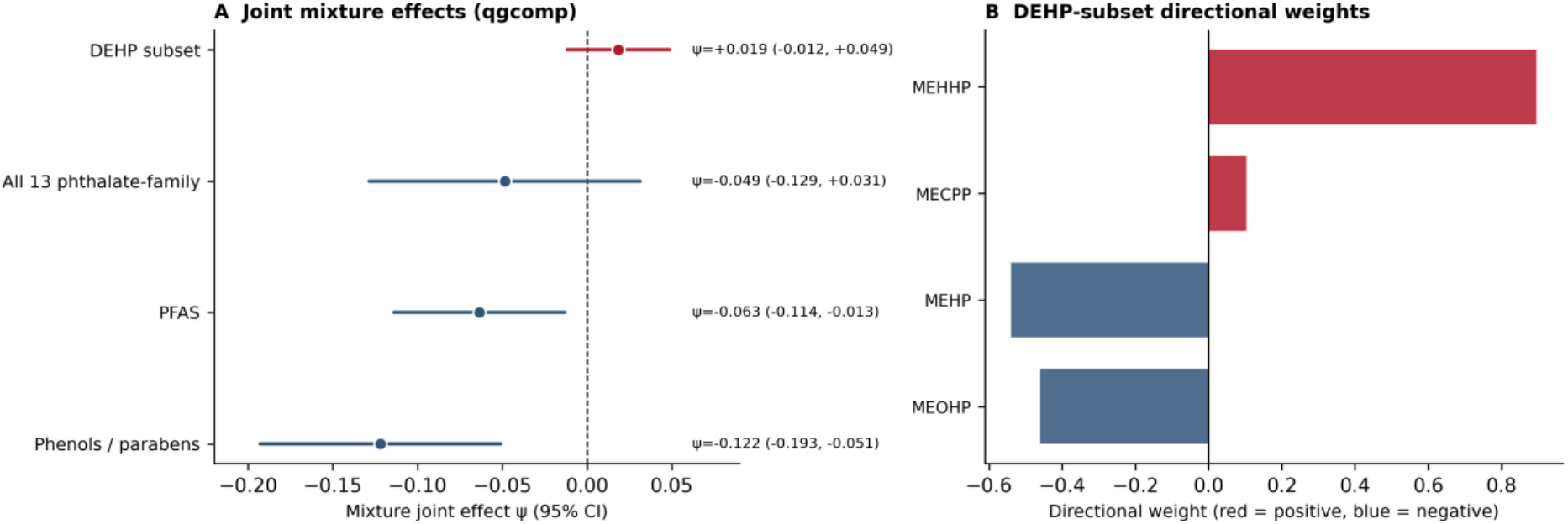
Family-resolved mixture analysis identifies MEHHP as the dominant DEHP contributor. (A) Quantile g-computation joint effects (primary unweighted models; ψ per simultaneous quartile increase, 95% CI) for the DEHP-metabolite subset (ψ=+0.019, −0.012 to +0.049), all 13 phthalate-family metabolites (ψ=−0.049, −0.129 to +0.031), PFAS (7 compounds; ψ=−0.063, −0.114 to −0.013), and phenols/parabens (ψ=−0.122, −0.193 to −0.051). The all-phthalate index is null-to-inverse despite a positive DEHP-subset effect, consistent with directional cancellation by non-DEHP substitute-plasticizer metabolites (mainly MCNP and MHNCH). (B) Directional weights for the DEHP-subset mixture: MEHHP carries 90% of the positive weight (remainder MECPP, 10%), whereas MEOHP (0.46) and MEHP (0.54) contribute to the negative direction in the joint model. Weights are conditional on the joint model; within-family weights are unstable under extreme collinearity (Spearman r up to 0.97; Table S26) and are interpreted only as between-family direction contrasts.

### 3.6 Subgroup analyses

The MEHHP–HOMA-IR association was consistent across sex (men β=0.060, women β=0.052; both P≤0.02; P_interaction=0.99), but differed by obesity status: the association was strong in non-obese participants (β=0.084, 95% CI 0.048 to 0.121; P<0.0001) and absent in participants with obesity (β=−0.009, 95% CI −0.061 to 0.044; P_interaction=0.007). Associations were directionally positive but weaker in participants aged ≥60 years (β=0.019, 95% CI −0.063 to 0.100) and did not differ by prediabetes status (P_interaction=0.45 and 0.69, respectively) (Supplementary Fig. S2). A sensitivity interaction model without BMI adjustment reproduced the same pattern (non-obese β=0.080, obese β=−0.005; P_interaction=0.006; Table S12), indicating that the interaction is not an artefact of adjusting for the stratifying variable. Because BMI may also lie on the causal pathway from exposure to insulin resistance, both effect modification and masking are plausible and cannot be distinguished cross-sectionally.

### 3.7 Independent-cycle replication (NHANES 2005–2010)

To test whether the MEHHP association is specific to the primary analytic period, we repeated the pipeline in NHANES 2005–2010 — three cycles assayed with the same laboratory methods but sharing no participants with the 2011–2018 sample. The identical exclusion cascade yielded 1,651 non-diabetic fasting adults (2005–2006: 505; 2007–2008: 538; 2009–2010: 608). The MEHHP association replicated closely: β=0.064 per log-unit (95% CI 0.033 to 0.096; P=2.3×10⁻⁴), versus β=0.055 (P=0.002) in the primary period. MEOHP, the second DEHP oxidative metabolite, replicated likewise (β=0.063, P=5.2×10⁻⁴); MECPP was directionally consistent but non-significant in both periods, and neither MCNP nor MEP reached significance in either period (Table S19). Per-cycle MEHHP estimates were positive in all three cycles (β=0.085, 0.064 and 0.034). A fixed-effect combination across periods gave β=0.060 (95% CI 0.037 to 0.083; P=2.6×10⁻⁷) with no detectable between-period heterogeneity (Cochran’s Q=0.16, P=0.69; I²=0%), indicating a temporally stable association across a 14-year span of US population exposure.

### 3.8 Machine-learning prediction of early insulin resistance

As a methodologically independent check on the mixture prioritization, a gradient-boosted classifier predicted early insulin resistance (HOMA-IR >2.6; prevalence 39.3%) from the full exposure panel plus clinical covariates under nested cross-validation. Discrimination was moderate but entirely attributable to clinical covariates: the full model reached an out-of-fold AUC of 0.766 versus 0.771 for covariates alone (ΔAUC −0.005, 95% bootstrap CI −0.017 to +0.007), whose upper bound excludes a clinically meaningful increment (≥0.01); calibration (slope 0.72, intercept +0.03) and decision-curve analysis confirmed no net-benefit gain (Table S20; Supplementary Fig. S3). The predictive null was robust to a DEHP-only panel (ΔAUC −0.006; Table S22) and a continuous-outcome regressor (ΔR²=+0.001, −0.018 to +0.019; Table S23). Aggregated out-of-fold TreeSHAP attributions, however, ranked MEHHP first among DEHP-family metabolites (mean |SHAP| 0.093 vs 0.078 for MECPP, 0.047 for MEOHP, 0.039 for MEHP), independently mirroring its dominant qgcomp weight, and its mean attribution was 32% larger in non-obese than in obese participants (0.235 vs 0.178; Supplementary Fig. S4), reproducing the survey-weighted obesity interaction (§3.6). The SHAP ranking thus constitutes a third, methodologically independent indication that the same metabolite dominates within the DEHP family; the absence of individual-level predictive gain is not a contradiction but the expected consequence of a small, correlated, population-level effect.

### 3.9 Mechanistic prioritization (hypothesis-generating)

Aggregating 929 PubChem BioAssay records yielded 830 compound–target pairs spanning 272 human genes; 70 core targets passed support thresholds (Table S6) and were dominated by nuclear receptors (ESR1, AR, PPARG, ESR2, PXR), consistent with the endocrine-disrupting signature of phthalates. Enrichment against the assay-covered background identified nuclear-receptor signaling as the dominant axis, with additional support for inflammatory response, cytochrome P450 oxidation, and pregnane X receptor signaling (Table S7); a Gene Ontology view independently recovered the same axes (Table S31), and a direct-evidence sensitivity spectrum retained the nuclear-receptor fingerprint (Fig. 4A–C). Eight literature-curated DEHP–insulin-resistance targets (CASP3, EGFR, IL6, NFKB1, PPARA, PPARG, PRKCA, TNF) were independently recovered. In MEHP-treated human liver organoids (GSE293605 [12]), 29 of 55 annotated core targets were differentially expressed (padj<0.05; enrichment OR=3.70, p=2.0×10⁻⁶; Table S8), with coherent insulin-axis perturbation (INSR +1.01; IRS1 −0.42; IRS2 −0.74) and differential expression of eight nuclear receptors including PPARA, PPARG, and PPARD (Fig. 4D); qualitative replication in MEHP-treated HepG2 cells confirmed MEHP-responsiveness of all five assayed core nuclear receptors with macrophage-state-dependent directions [32]. Three layers bound the plausibility of this network: curated in-vitro potencies at PPARγ, PPARα, and PXR exceed the urinary MEHHP 75th percentile (≈39 nM) by roughly 200- to 1,400-fold, implying weak single-receptor engagement at population exposures (Table S16); core-target expression localized to hepatocytes and Kupffer cells (Table S18); and the target-level cis-MR screen (16 core genes, all F>16) genetically linked NR4A2, NR1H3 (tissue-opposite instruments), and TGFB1 to type 2 diabetes (Table S17), while against MAGIC fasting insulin only a liver NR3C2 signal survived FDR correction (Table S24). Per-layer numerical results are reported in Supplementary Note S3.

**Figure 4.**
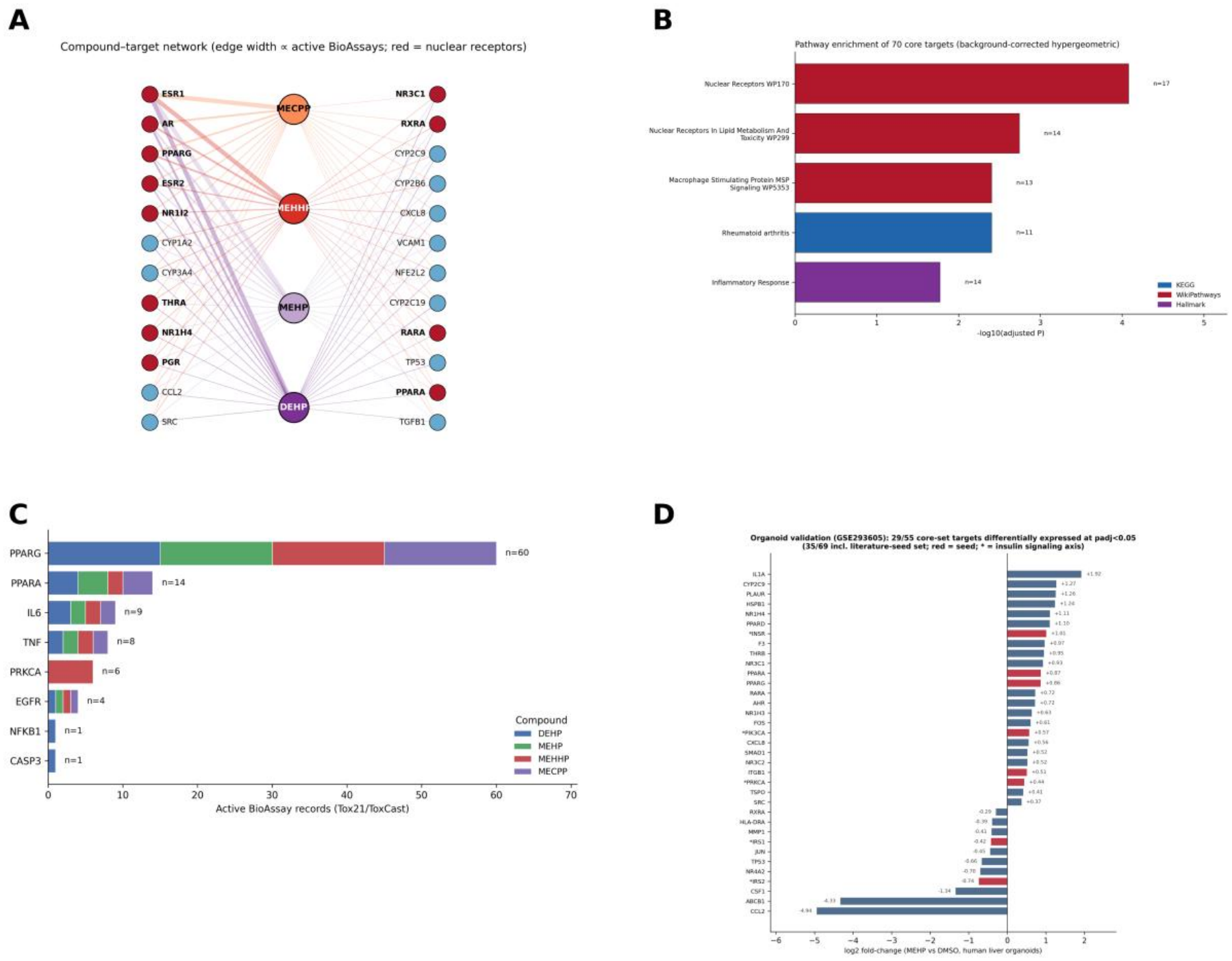
Mechanistic prioritization of DEHP metabolites (hypothesis-generating). (A) Compound–target network: four DEHP-family compounds (DEHP, MEHP, MEHHP, MECPP) and the 24 highest-support core targets (of 70; full set in Table S6) derived from 929 experimental PubChem BioAssay records (Tox21/ToxCast); edge width ∝ number of active assay records; node color denotes target class (nuclear receptors in red). (B) Top enriched pathways (hypergeometric vs assay-covered background, BH q<0.05; KEGG/WikiPathways/Hallmark) — nuclear receptor signaling, nuclear receptors in lipid metabolism and toxicity, macrophage stimulating protein (MSP) signaling, rheumatoid arthritis, and inflammatory response; the full enrichment list, including cytochrome P450 oxidation and pregnane X receptor signaling, is provided in Table S7. (C) Independent recovery: 8 literature-curated DEHP–insulin-resistance targets (CASP3, EGFR, IL6, NFKB1, PPARA, PPARG, PRKCA, TNF) recapitulated by the assay-based spectrum. (D) External validation in MEHP-treated human liver organoids (GSE293605, n=3 vs 3): 29 of 55 annotated core targets differentially expressed at padj<0.05 (20 up, 9 down); red bars denote literature-seed targets and asterisks mark the insulin signaling axis (INSR +1.01, IRS1 −0.42, IRS2 −0.74, PIK3CA +0.57, PRKCA +0.44).

## 4. Discussion

In this nationally representative sample of non-diabetic adults, DEHP oxidative metabolites — most prominently MEHHP — were consistently and positively associated with HOMA-IR, with a near-monotonic dose–response and robustness to behavioral covariates. Mixture analysis identified MEHHP as the dominant positive-weight contributor within the DEHP family (90% of positive weight), while the all-phthalate index was null, and the association was concentrated in non-obese adults (P_interaction=0.007). An illustrative population-attributable-fraction calculation attributes ≈3.6% of elevated HOMA-IR to higher MEHHP exposure — an order-of-magnitude anchor for policy discussion, not a policy-ready estimate (Table S33). The MEHHP association replicated in the non-overlapping NHANES 2005–2010 cycles (n=1,651; β=0.064, P=2.3×10⁻⁴; two-period pooled β=0.060, I²=0%; Table S19), and computational toxicology placed nuclear receptors (ESR1, AR, PPARG, ESR2, PXR) at the top of the target spectrum.

A generalizable lesson for mixture epidemiology. Our results clarify how exposure-index construction shapes phthalate–metabolism associations (Fig. 1) [43]: pooling all 13 phthalate-family metabolites canceled the positive DEHP signal against inverse weights from substitute-plasticizer metabolites (directional cancellation, statistically suggestive at Δψ two-sided p=0.056; Table S14), and a toy simulation reproduces this attenuation mechanistically (Supplementary Note S1; Supplementary Fig. S5). This pattern converges with independent evidence: Chen et al. detected a DEHP–HOMA-IR association only after resolving phthalate burden into latent factors (0.094 log-unit per IQR of the latent DEHP factor) [8] — comparable to the interquartile single-metabolite MEHHP contrast implied by our estimate (β=0.055 per log-unit × survey-weighted IQR of log-MEHHP ≈ 0.077 log-HOMA-IR); Webb et al. identified an oxidative terephthalate metabolite as the dominant mixture contributor to HOMA-IR [9]; and MEHP — the immediate precursor of MEHHP — caused dose-dependent hepatic glucose dysregulation in human liver organoids [12]. Our analysis resolves this convergence to the single-metabolite level in a nationally representative population. The concentration of the association in non-obese adults admits both a masking interpretation (adiposity-driven insulin resistance drowning the environmental signal) and a genuine-susceptibility interpretation, which cannot be separated cross-sectionally; residual dietary confounding cannot be excluded either, so the interaction is hypothesis-generating pending prospective replication (Supplementary Note S4).

The target spectrum provides a plausible molecular substrate: estrogen receptor signaling (ESR1/ESR2) and PPARG are established regulators of adipogenesis, hepatic insulin sensitivity, and β-cell function [44], and PXR links xenobiotic sensing to gluconeogenesis and lipid homeostasis [45]. The organoid insulin-axis pattern (INSR up-regulation with IRS1/IRS2 down-regulation) mirrors the compensatory receptor response documented in insulin-resistant states, and the population component decomposition — the MEHHP association carried almost entirely by fasting insulin rather than glucose (Table S29) — closes this loop at the population level.

These mechanistic analyses are hypothesis-generating: they prioritize candidates and pathways rather than establish causal molecular events, and we grade each evidence layer explicitly (Table S35). Three orthogonal layers further bound the interpretation: the potency–exposure margin (Table S16) implies that any single-receptor engagement at population exposures is weak, favoring small concurrent effects across a nuclear-receptor network [46] localized to hepatocytes and Kupffer cells (Table S18); and the cis-MR screen genetically links NR4A2, NR1H3, and TGFB1 to type 2 diabetes, with a distinct liver NR3C2 signal against fasting insulin that did not extend to diabetes (Tables S17, S24).

Strengths include a nationally representative non-diabetic sample focusing on the reversible early-dysregulation window; a multi-class exposure panel of 27 analytes; a mixture framework that explicitly quantifies within-class directional weight heterogeneity; and a four-tier design in which population statistics, dose–response shape, mixture weights, and experimental toxicology each provide an independent filter, reducing the risk of chasing a single spurious association.

From a public-health perspective, DEHP remains one of the highest-production-volume plasticizers, and its major exposure routes — food-contact materials, medical devices, and occupational PVC processing — are modifiable. The study window captures this regulatory transition in progress: within the analytic sample, DEHP metabolite concentrations fell by approximately 20–45% across the four cycles while the DINCH substitute marker MHNCH more than doubled (Table S37). The weighted interquartile MEHHP contrast in this population (2.7 to 10.8 ng/mL) corresponds, under the survey-weighted estimate, to approximately 8% lower HOMA-IR — comparable to a 1.3 kg/m² lower BMI in the same model. Effects of this magnitude across a highly exposed population are relevant to primary prevention, and the juxtaposition of this population-level benefit with the null individual-level predictive increment (§3.8) illustrates the classic prevention paradox [47]. That the association was detectable in non-obese, non-diabetic adults — a population in which preventive intervention is most effective — strengthens the case for exposure-reduction policies. At the same time, a cross-sectional design with a single spot-urine measurement does not support deriving safety thresholds; our results argue for prioritizing MEHHP in prospective and regulatory evaluation rather than defining a permissible level.

Several limitations warrant note (extended treatment in Supplementary Note S5). First, the cross-sectional design precludes causal inference, and single spot-urine metabolites reflect recent exposure with substantial within-person variability [48]; such misclassification attenuates rather than inflates estimates, as reliability-corrected estimates indicate, although extrapolating reliability ratios from pregnancy cohorts adds uncertainty (Table S25). Second, eight analytes had detection rates below 70%; sensitivity analyses (detected/undetected modeling, Table S3; multiple imputation, Table S13) yielded no positive association for any low-detection analyte, so inverse signals are reported descriptively. Third, the DEHP-subset mixture estimate had a confidence interval crossing zero, the paired Δψ test did not reach two-sided significance, and conditional within-family weights are unstable at r up to 0.97; quantile g-computation and the machine-learning layer were unweighted within-sample estimates, and replication within the same national survey does not substitute for independent cohorts. The 2011–2018 window is not arbitrary: it is the most recent national record in which all three exposure classes were measured under consistent protocols. NHANES suspended urinary phthalate measurement after 2017–2018 and resumed only in the relaunched 2025–2027 cycle, leaving a gap of roughly a decade before newer microdata become available (∼2029); until then, the 2011–2018 window remains the entire basis for national-scale phthalate–health inference — the same NHANES urinary biomonitoring series on which U.S. EPA’s 2025 draft cumulative risk analysis relies, with the 2017–2018 cycle as its most recent exposure basis [49]. Fourth, the target spectrum derives from in vitro assays at supra-physiological concentrations with partial structural-analogue extrapolation, and the transcriptomic layers used MEHP (the hydrolytic precursor of MEHHP) with n=3 per group — supportive, not confirmatory; the cis-MR screen uses single lead instruments that cannot exclude horizontal pleiotropy [50] (Tables S16, S17, S24). Finally, residual confounding remains possible despite FDR control; the E-value analysis quantifies this concern (Table S21).

In conclusion, our findings suggest that within-class directional heterogeneity may contribute to null results from total-phthalate mixture indices, and identify MEHHP as a priority candidate for early insulin resistance. The association was concentrated in non-obese adults and carried almost entirely by fasting insulin rather than fasting glucose, converging with insulin-axis perturbation in MEHP-exposed human liver organoids. Confirmation requires prospectively repeated exposure assessment, survey-weighted mixture models and complementary mixture approaches (e.g., Bayesian kernel machine regression fitted with survey weights at full scale [51]; the present unweighted subsample layer is reported in Table S32), and mechanistic studies using the oxidative metabolites themselves at environmentally relevant doses.

---

**Supplementary Figure S1. Participant flow and analytic framework: 39,156 screened NHANES 2011–2018 participants to 2,254 non-diabetic adults in the fasting subsample.**

**Supplementary Figure S2. Subgroup associations of MEHHP with log-HOMA-IR.** Survey-weighted β coefficients (95% CI) within pre-specified subgroups (sex, obesity [BMI ≥30 kg/m²], age ≥60 years, prediabetes status); multiplicative interaction P values from Wald tests. The association was concentrated in non-obese participants (β=0.084, 0.048 to 0.121) and absent in participants with obesity (β=−0.009; P_interaction=0.007), with no modification by sex, age, or glycemic status.

**Supplementary Figure S3. Machine-learning layer for early insulin resistance (LightGBM, nested cross-validation).** LightGBM nested cross-validation (n = 2,134, prevalence 39.3%); out-of-fold discrimination: AUC 0.766 for the full model versus 0.771 for covariates only (ΔAUC −0.005; Table S20). A: top-15 features by aggregated out-of-fold TreeSHAP (red = EDC exposures, gray = covariates). B: calibration curves on out-of-fold predictions for the full model versus covariates only. C: decision curve analysis (net benefit across threshold probabilities).

**Supplementary Figure S4. MEHHP SHAP dependence in the machine-learning layer.** A: per-sample TreeSHAP attribution of MEHHP versus log urinary MEHHP, colored by obesity status (blue: BMI < 30; red: BMI ≥ 30). B: mean absolute MEHHP attribution by obesity stratum — 32% larger in non-obese participants, independently mirroring the survey-weighted obesity interaction (§3.6).

**Supplementary Figure S5. Toy simulation of directional cancellation and conditional-weight instability (Supplementary Note S1).** Toy simulation of directional cancellation and conditional-weight instability (Supplementary Note S1). A: effect estimates by exposure-index construction (mean ± SD over 200 replicates). B: distribution of the conditional coefficient of Z2 across Z1–Z2 correlations; percentage of sign-flipped replicates annotated.

## Declarations

### CRediT Authorship Contribution Statement

**Dong Cui**: Conceptualization, Methodology, Formal analysis, Investigation, Writing – original draft, Visualization. **Xiangyu Ma**: Data curation, Software, Validation, Writing – review & editing. **Jingbin Zhang**: Methodology, Resources, Writing – review & editing. **Yuan Kong**: Supervision, Writing – review & editing. **Hao Yu**: Conceptualization, Supervision, Project administration, Writing – review & editing.

### Declaration of Generative AI and AI-Assisted Technologies

During the preparation of this work, the authors used AI-assisted tools (Kimi, Moonshot AI) for literature screening support, code drafting, and language editing. After using these tools, the authors reviewed and edited the content as needed and take full responsibility for the content of the publication.

### Data Availability Statement

All data used in this study are publicly available: NHANES 2005–2018 laboratory, questionnaire, and examination data are available from the CDC (https://www.cdc.gov/nchs/nhanes/); the transcriptomic validation datasets are available from the Gene Expression Omnibus under accessions GSE293605 and GSE160826. Compound bioactivity records were retrieved from PubChem BioAssay and ChEMBL. Single-cell expression data were taken from the Human Protein Atlas single-cell consensus; cis-eQTL statistics from GTEx v10 via the eQTL Catalogue (QTD000266, QTD000356); type 2 diabetes summary statistics from FinnGen R12; fasting-insulin summary statistics from the MAGIC consortium. Analysis code is publicly available at https://github.com/Cuid11/mehhp-homair-nhanes and archived at https://doi.org/10.5281/zenodo.24714011.

## References

[1] Sun H, Saeedi P, Karuranga S, Pinkepank M, Ogurtsova K, Duncan BB, et al. IDF Diabetes Atlas: Global, regional and country-level diabetes prevalence estimates for 2021 and projections for 2045. Diabetes Res Clin Pract. 2022;183:109119. PMID: 34879977

[2] Galaviz KI, Weber MB, Suvada K BS, Gujral UP, Wei J, Merchant R, et al. Interventions for Reversing Prediabetes: A Systematic Review and Meta-Analysis. Am J Prev Med. 2022;62(4):614–625. PMID: 35151523

[3] Gore AC, Chappell VA, Fenton SE, Flaws JA, Nadal A, Prins GS, et al. Executive Summary to EDC-2: The Endocrine Society’s Second Scientific Statement on Endocrine-Disrupting Chemicals. Endocr Rev. 2015;36(6):593–602. PMID: 26414233

[4] Calafat AM, Wong LY, Kuklenyik Z, Reidy JA, Needham LL. Polyfluoroalkyl chemicals in the U.S. population: data from the National Health and Nutrition Examination Survey (NHANES) 2003-2004 and comparisons with NHANES 1999-2000. Environ Health Perspect. 2007;115(11):1596-1602. PMID: 18007991

[5] Silva MJ, Barr DB, Reidy JA, Malek NA, Hodge CC, Caudill SP, et al. Urinary levels of seven phthalate metabolites in the U.S. population from the National Health and Nutrition Examination Survey (NHANES) 1999-2000. Environ Health Perspect. 2004;112(3):331-338. PMID: 14998749

[6] Calafat AM, Ye X, Wong LY, Reidy JA, Needham LL. Exposure of the U.S. population to bisphenol A and 4-tertiary-octylphenol: 2003-2004. Environ Health Perspect. 2008;116(1):39-44. PMID: 18197297

[7] Blount BC, Silva MJ, Caudill SP, Needham LL, Pirkle JL, Sampson EJ, et al. Levels of seven urinary phthalate metabolites in a human reference population. Environ Health Perspect. 2000;108(10):979–982. PMID: 11049818

[8] Chen Y, Feuerstahler L, Martinez-Steele E, Buckley JP, Liu SH. Phthalate mixtures and insulin resistance: an item response theory approach to quantify exposure burden to phthalate mixtures. J Expo Sci Environ Epidemiol. 2024;34(4):581–590. PMID: 36966251

[9] Webb MD, Sathyanarayana S, Day DB, Trabulsi JC, Park JW, Melough MM. Phthalate and Terephthalate Mixtures, Cardiometabolic Risk Factors, and the Role of Oxidative Stress: Evidence from NHANES 2015-2018. Cardiovasc Toxicol. 2026;26(10). PMID: 42726188

[10] Hauser R, Calafat AM. Phthalates and human health. Occup Environ Med. 2005;62(11):806-818. PMID: 16234408

[11] Useini A, Engelberger F, Künze G, Sträter N. Structural basis of the activation of PPARγ by the plasticizer metabolites MEHP and MINCH. Environ Int. 2023;173:107822. PMID: 36841188

[12] Liu H, Yang Z, Tian Y, Zhuang Z, Shi M, Cui H, et al. Phthalates exposure as a risk factor for gestational diabetes mellitus: Integrated evidence from epidemiological and human liver organoids studies. Ecotoxicol Environ Saf. 2025;306:119305. PMID: 41161237

[13] Trasande L, Spanier AJ, Sathyanarayana S, Attina TM, Blustein J. Urinary phthalates and increased insulin resistance in adolescents. Pediatrics. 2013;132(3):e646–e655. PMID: 23958772

[14] James-Todd T, Stahlhut R, Meeker JD, Powell SG, Hauser R, Huang T, et al. Urinary phthalate metabolite concentrations and diabetes among women in the National Health and Nutrition Examination Survey (NHANES) 2001-2008. Environ Health Perspect. 2012;120(9):1307–1313. PMID: 22796563

[15] Koch HM, Bolt HM, Angerer J. Di(2-ethylhexyl)phthalate (DEHP) metabolites in human urine and serum after a single oral dose of deuterium-labelled DEHP. Arch Toxicol. 2004;78(3):123–130. PMID: 14576974

[16] Silva MJ, Samandar E, Preau JL Jr, Reidy JA, Needham LL, Calafat AM. Quantification of 22 phthalate metabolites in human urine. J Chromatogr B Analyt Technol Biomed Life Sci. 2007;860(1):106–112. PMID: 17997365

[17] O’Brien KM, Upson K, Buckley JP. Lipid and Creatinine Adjustment to Evaluate Health Effects of Environmental Exposures. Curr Environ Health Rep. 2017;4(1):44–50. PMID: 28097619

[18] Matthews DR, Hosker JP, Rudenski AS, Naylor BA, Treacher DF, Turner RC. Homeostasis model assessment: insulin resistance and beta-cell function from fasting plasma glucose and insulin concentrations in man. Diabetologia. 1985;28(7):412–419. PMID: 3899825

[19] Gayoso-Diz P, Otero-González A, Rodriguez-Alvarez MX, Gude F, García F, De Francisco A, et al. Insulin resistance (HOMA-IR) cut-off values and the metabolic syndrome in a general adult population: effect of gender and age: EPIRCE cross-sectional study. BMC Endocr Disord. 2013;13:47. PMID: 24131857

20. American Diabetes Association Professional Practice Committee. 2. Diagnosis and Classification of Diabetes: Standards of Care in Diabetes-2024. Diabetes Care. 2024;47(Suppl 1):S20-S42. PMID: 38078589

21. National Center for Health Statistics. National Health and Nutrition Examination Survey: analytic guidelines. Centers for Disease Control and Prevention. https://wwwn.cdc.gov/nchs/nhanes/analyticguidelines.aspx (accessed November 2026).

[22] Lumley T. Analysis of complex survey samples. J Stat Softw. 2004;9(8):1–19.

[23] Keil AP, Buckley JP, O’Brien KM, Ferguson KK, Zhao S, White AJ. A Quantile-Based g-Computation Approach to Addressing the Effects of Exposure Mixtures. Environ Health Perspect. 2020;128(4):47004. PMID: 32255670

[24] Carrico C, Gennings C, Wheeler DC, Factor-Litvak P. Characterization of Weighted Quantile Sum Regression for Highly Correlated Data in a Risk Analysis Setting. J Agric Biol Environ Stat. 2015;20(1):100–120. PMID: 30505142

[25] Ke G, Meng Q, Finley T, et al. LightGBM: a highly efficient gradient boosting decision tree. Adv Neural Inf Process Syst. 2017;30:3146–3154.

[26] Lundberg SM, Lee SI. A unified approach to interpreting model predictions. Adv Neural Inf Process Syst. 2017;30:4765–4774.

[27] VanderWeele TJ, Ding P. Sensitivity Analysis in Observational Research: Introducing the E-Value. Ann Intern Med. 2017;167(4):268–274. PMID: 28693043

[28] Kim S, Chen J, Cheng T, Gindulyte A, He J, He S, et al. PubChem 2023 update. Nucleic Acids Res. 2023;51(D1):D1373-D1380. PMID: 36305812

[29] Judson RS, Houck KA, Kavlock RJ, Knudsen TB, Martin MT, Mortensen HM, et al. In vitro screening of environmental chemicals for targeted testing prioritization: the ToxCast project. Environ Health Perspect. 2010;118(4):485–492. PMID: 20368123

[30] Kuleshov MV, Jones MR, Rouillard AD, Fernandez NF, Duan Q, Wang Z, et al. Enrichr: a comprehensive gene set enrichment analysis web server 2016 update. Nucleic Acids Res. 2016;44(W1):W90–W97. PMID: 27141961

[31] Love MI, Huber W, Anders S. Moderated estimation of fold change and dispersion for RNA-seq data with DESeq2. Genome Biol. 2014;15(12):550. PMID: 25516281

[32] Xu M, Li Y, Wang X, Zhang Q, Wang L, Zhang X, et al. Role of Hepatocyte-and Macrophage-Specific PPARγ in Hepatotoxicity Induced by Diethylhexyl Phthalate in Mice. Environ Health Perspect. 2022;130(1):17005. PMID: 35019730

[33] Zdrazil B, Felix E, Hunter F, Manners EJ, Blackshaw J, Corbett S, et al. The ChEMBL Database in 2023: a drug discovery platform spanning multiple bioactivity data types and time periods. Nucleic Acids Res. 2024;52(D1):D1180–D1192. PMID: 37933841

[34] Karlsson M, Zhang C, Méar L, Zhong W, Digre A, Katona B, et al. A single-cell type transcriptomics map of human tissues. Sci Adv. 2021;7(31). PMID: 34321199

[35] Kerimov N, Hayhurst JD, Peikova K, Manning JR, Walter P, Kolberg L, et al. A compendium of uniformly processed human gene expression and splicing quantitative trait loci. Nat Genet. 2021;53(9):1290–1299. PMID: 34493866

[36] Kurki MI, Karjalainen J, Palta P, Sipilä TP, Kristiansson K, Donner KM, et al. FinnGen provides genetic insights from a well-phenotyped isolated population. Nature. 2023;613(7944):508–518. PMID: 36653562

[37] Chen J, Spracklen CN, Marenne G, Varshney A, Corbin LJ, Luan J, et al. The trans-ancestral genomic architecture of glycemic traits. Nat Genet. 2021;53(6):840–860. PMID: 34059833

[38] Davey Smith G, Hemani G. Mendelian randomization: genetic anchors for causal inference in epidemiological studies. Hum Mol Genet. 2014;23(R1):R89–R98. PMID: 25064373

[39] Cardenas A, Gold DR, Hauser R, Kleinman KP, Hivert MF, Calafat AM, et al. Plasma Concentrations of Per- and Polyfluoroalkyl Substances at Baseline and Associations with Glycemic Indicators and Diabetes Incidence among High-Risk Adults in the Diabetes Prevention Program Trial. Environ Health Perspect. 2017;125(10):107001. PMID: 28974480

[40] Adibi JJ, Whyatt RM, Williams PL, Calafat AM, Camann D, Herrick R, et al. Characterization of phthalate exposure among pregnant women assessed by repeat air and urine samples. Environ Health Perspect. 2008;116(4):467–473. PMID: 18414628

[41] Cantonwine DE, Cordero JF, Rivera-González LO, Anzalota Del Toro LV, Ferguson KK, Mukherjee B, et al. Urinary phthalate metabolite concentrations among pregnant women in Northern Puerto Rico: distribution, temporal variability, and predictors. Environ Int. 2014;62:1–11. PMID: 24161445

[42] Schütze A, Otter R, Modick H, Langsch A, Brüning T, Koch HM. Additional oxidized and alkyl chain breakdown metabolites of the plasticizer DINCH in urine after oral dosage to human volunteers. Arch Toxicol. 2017;91(1):179–188. PMID: 26976210

[43] Braun JM, Gennings C, Hauser R, Webster TF. What Can Epidemiological Studies Tell Us about the Impact of Chemical Mixtures on Human Health?. Environ Health Perspect. 2016;124(1):A6–A9. PMID: 26720830

[44] Montaigne D, Butruille L, Staels B. PPAR control of metabolism and cardiovascular functions. Nat Rev Cardiol. 2021;18(12):809–823. PMID: 34127848

[45] Hukkanen J, Hakkola J, Rysä J. Pregnane X receptor (PXR)--a contributor to the diabetes epidemic?. Drug Metabol Drug Interact. 2014;29(1):3–15. PMID: 24166671

[46] Heindel JJ, Blumberg B, Cave M, Machtinger R, Mantovani A, Mendez MA, et al. Metabolism disrupting chemicals and metabolic disorders. Reprod Toxicol. 2017;68:3–33. PMID: 27760374

[47] Rose G. Sick individuals and sick populations. Int J Epidemiol. 1985;14(1):32-38. PMID: 3872850

[48] Aylward LL, Lorber M, Hays SM. Urinary DEHP metabolites and fasting time in NHANES. J Expo Sci Environ Epidemiol. 2011;21(6):615–624. PMID: 21847144

49. U.S. Environmental Protection Agency. Draft cumulative risk analysis of phthalates under the Toxic Substances Control Act (released January 6, 2025; revised draft TSD 2025). Available at: https://www.epa.gov/chemicals-under-tsca/epa-releases-draft-tsca-risk-evaluation-dchp-draft-cumulative-risk-analysis

[50] Burgess S, Thompson SG. Multivariable Mendelian randomization: the use of pleiotropic genetic variants to estimate causal effects. Am J Epidemiol. 2015;181(4):251–260. PMID: 25632051

[51] Bobb JF, Valeri L, Claus Henn B, Christiani DC, Wright RO, Mazumdar M, et al. Bayesian kernel machine regression for estimating the health effects of multi-pollutant mixtures. Biostatistics. 2015;16(3):493–508. PMID: 25532525

