## Supplementary Materials for "Within-family resolution of phthalate mixtures identifies the DEHP metabolite MEHHP as a survey-weighted insulin-resistance signal in US adults"

### Supplementary Methods: sensitivity analyses

Four pre-specified sensitivity analyses were conducted: **S1** excluded 37 participants self-reporting "borderline" diabetes; **S2** remodeled the eight analytes with <70% detection as detected/undetected binary indicators; **S3** re-weighted using fasting-subsample weights; **S4** additionally adjusted for smoking status, current alcohol use, and physical activity. All models are survey-weighted (strata/PSU, NHANES 8-year weights) with the primary covariate set (age, sex, race/ethnicity, poverty–income ratio, education, BMI, log urinary creatinine, survey cycle).

### Table S1. Single-exposure associations with secondary outcomes (OR per log-unit)

#### S1a. Elevated HOMA-IR (>2.6), survey-weighted logistic regression

| Class | Analyte | OR (95% CI) | p | FDR q |
|---|---|---|---|---|
| PHTHALATE | MCNP | 0.83 (0.72, 0.96) | 0.015 | 0.197 |
| PHTHALATE | MCOP | 0.97 (0.86, 1.08) | 0.559 | 0.781 |
| PHTHALATE | MECPP | 1.05 (0.90, 1.22) | 0.544 | 0.781 |
| PHTHALATE | MnBP | 1.07 (0.90, 1.27) | 0.448 | 0.781 |
| PHTHALATE | MCPP | 1.03 (0.92, 1.15) | 0.635 | 0.781 |
| PHTHALATE | MEP | 0.93 (0.85, 1.02) | 0.126 | 0.781 |
| PHTHALATE | MEHHP | 1.10 (0.96, 1.27) | 0.190 | 0.781 |
| PHTHALATE | MiBP | 0.94 (0.78, 1.13) | 0.497 | 0.781 |
| PHTHALATE | MINP | 1.04 (0.91, 1.19) | 0.563 | 0.781 |
| PHTHALATE | MEOHP | 1.04 (0.90, 1.20) | 0.605 | 0.781 |
| PHTHALATE | MBzP | 0.97 (0.84, 1.11) | 0.661 | 0.781 |
| PHTHALATE | MHNCH | 0.98 (0.83, 1.16) | 0.806 | 0.841 |
| PHTHALATE | MEHP | 1.02 (0.85, 1.22) | 0.841 | 0.841 |
| PHENOL_PARABEN | Benzophenone-3 | 0.92 (0.86, 0.99) | 0.023 | 0.147 |
| PHENOL_PARABEN | Ethyl paraben | 0.91 (0.83, 0.99) | 0.042 | 0.147 |
| PHENOL_PARABEN | Methyl paraben | 0.94 (0.86, 1.03) | 0.193 | 0.451 |
| PHENOL_PARABEN | Butyl paraben | 0.95 (0.84, 1.07) | 0.388 | 0.543 |
| PHENOL_PARABEN | Triclosan | 0.97 (0.90, 1.04) | 0.364 | 0.543 |
| PHENOL_PARABEN | Propyl paraben | 0.97 (0.90, 1.06) | 0.541 | 0.631 |
| PHENOL_PARABEN | BPA | 0.99 (0.87, 1.12) | 0.860 | 0.860 |
| PFAS | PFUnDA | 0.69 (0.54, 0.89) | 0.006 | 0.043 |
| PFAS | PFDA | 0.77 (0.62, 0.96) | 0.022 | 0.078 |
| PFAS | PFOA | 0.82 (0.68, 0.98) | 0.036 | 0.084 |
| PFAS | PFNA | 0.84 (0.69, 1.02) | 0.086 | 0.151 |
| PFAS | PFHxS | 0.90 (0.76, 1.06) | 0.199 | 0.279 |
| PFAS | Me-PFOSA-AcOH | 1.04 (0.90, 1.21) | 0.578 | 0.674 |
| PFAS | PFOS | 1.00 (0.83, 1.19) | 0.981 | 0.981 |

#### S1b. Prediabetes (ADA criteria), survey-weighted logistic regression

| Class | Analyte | OR (95% CI) | p | FDR q |
|---|---|---|---|---|
| PHTHALATE | MECPP | 1.20 (1.03, 1.39) | 0.021 | 0.187 |
| PHTHALATE | MnBP | 1.15 (1.00, 1.32) | 0.065 | 0.187 |

| Class | Analyte | OR (95% CI) | p | FDR q |
|---|---|---|---|---|
| PHTHALATE | MEHHP | 1.18 (1.02, 1.37) | 0.035 | 0.187 |
| PHTHALATE | MHNCH | 1.13 (0.99, 1.29) | 0.086 | 0.187 |
| PHTHALATE | MiBP | 1.15 (1.01, 1.31) | 0.044 | 0.187 |
| PHTHALATE | MEOHP | 1.15 (0.98, 1.33) | 0.086 | 0.187 |
| PHTHALATE | MEHP | 1.09 (0.93, 1.28) | 0.299 | 0.554 |
| PHTHALATE | MBzP | 1.07 (0.92, 1.23) | 0.380 | 0.617 |
| PHTHALATE | MEP | 1.04 (0.94, 1.15) | 0.475 | 0.686 |
| PHTHALATE | MINP | 0.97 (0.84, 1.11) | 0.619 | 0.804 |
| PHTHALATE | MCOP | 1.02 (0.90, 1.16) | 0.771 | 0.911 |
| PHTHALATE | MCNP | 0.98 (0.84, 1.16) | 0.849 | 0.920 |
| PHTHALATE | MCPP | 1.00 (0.88, 1.15) | 0.975 | 0.975 |
| PHENOL_PARABEN | Methyl paraben | 0.94 (0.87, 1.01) | 0.092 | 0.645 |
| PHENOL_PARABEN | Benzophenone-3 | 1.02 (0.95, 1.08) | 0.609 | 0.977 |
| PHENOL_PARABEN | BPA | 1.00 (0.85, 1.16) | 0.970 | 0.977 |
| PHENOL_PARABEN | Butyl paraben | 0.98 (0.90, 1.07) | 0.622 | 0.977 |
| PHENOL_PARABEN | Ethyl paraben | 0.99 (0.92, 1.07) | 0.817 | 0.977 |
| PHENOL_PARABEN | Propyl paraben | 1.00 (0.94, 1.06) | 0.977 | 0.977 |
| PHENOL_PARABEN | Triclosan | 0.97 (0.92, 1.03) | 0.335 | 0.977 |
| PFAS | Me-PFOSA-AcOH | 0.91 (0.79, 1.05) | 0.216 | 0.715 |
| PFAS | PFDA | 1.05 (0.92, 1.20) | 0.495 | 0.715 |
| PFAS | PFNA | 1.05 (0.90, 1.24) | 0.533 | 0.715 |
| PFAS | PFUnDA | 1.07 (0.88, 1.31) | 0.511 | 0.715 |
| PFAS | PFOA | 0.95 (0.77, 1.16) | 0.612 | 0.715 |
| PFAS | PFOS | 1.05 (0.92, 1.20) | 0.455 | 0.715 |
| PFAS | PFHxS | 1.01 (0.85, 1.20) | 0.934 | 0.934 |

### Table S2. excluding borderline diabetes (n=37), log HOMA-IR

| Class | Analyte | β (95% CI) | p | FDR q |
|---|---|---|---|---|
| PHTHALATE | MEHHP | +0.057 (+0.026, +0.088) | <0.001 | 0.011 |
| PHTHALATE | MEP | −0.030 (−0.050, −0.010) | 0.005 | 0.033 |
| PHTHALATE | MECPP | +0.041 (+0.010, +0.072) | 0.013 | 0.048 |
| PHTHALATE | MEOHP | +0.043 (+0.010, +0.077) | 0.015 | 0.048 |
| PHTHALATE | MCNP | −0.037 (−0.075, +0.002) | 0.067 | 0.174 |
| PHTHALATE | MINP | +0.033 (−0.004, +0.071) | 0.089 | 0.194 |
| PHTHALATE | MnBP | +0.022 (−0.012, +0.055) | 0.208 | 0.338 |
| PHTHALATE | MHNCH | +0.035 (−0.018, +0.089) | 0.201 | 0.338 |
| PHTHALATE | MEHP | +0.025 (−0.021, +0.070) | 0.292 | 0.421 |
| PHTHALATE | MBzP | +0.010 (−0.025, +0.045) | 0.583 | 0.758 |
| PHTHALATE | MCPP | +0.005 (−0.023, +0.034) | 0.714 | 0.844 |
| PHTHALATE | MCOP | +0.002 (−0.027, +0.032) | 0.879 | 0.942 |
| PHTHALATE | MiBP | +0.002 (−0.039, +0.042) | 0.942 | 0.942 |
| PHENOL_PARABEN | Ethyl paraben | −0.040 (−0.059, −0.021) | <0.001 | 0.002 |
| PHENOL_PARABEN | Benzophenone-3 | −0.028 (−0.047, −0.008) | 0.009 | 0.021 |
| PHENOL_PARABEN | Methyl paraben | −0.028 (−0.047, −0.009) | 0.007 | 0.021 |
| PHENOL_PARABEN | Butyl paraben | −0.026 (−0.054, +0.003) | 0.088 | 0.133 |
| PHENOL_PARABEN | Propyl paraben | −0.017 (−0.036, +0.002) | 0.095 | 0.133 |
| PHENOL_PARABEN | Triclosan | −0.004 (−0.020, +0.012) | 0.589 | 0.687 |
| PHENOL_PARABEN | BPA | +0.004 (−0.032, +0.039) | 0.837 | 0.837 |
| PFAS | PFDA | −0.063 (−0.108, −0.019) | 0.008 | 0.037 |
| PFAS | PFUnDA | −0.068 (−0.118, −0.018) | 0.011 | 0.037 |
| PFAS | PFOA | −0.044 (−0.092, +0.004) | 0.080 | 0.187 |
| PFAS | PFNA | −0.039 (−0.092, +0.014) | 0.160 | 0.280 |
| PFAS | PFHxS | −0.025 (−0.074, +0.024) | 0.319 | 0.447 |
| PFAS | Me-PFOSA-AcOH | +0.012 (−0.030, +0.054) | 0.580 | 0.676 |
| PFAS | PFOS | +0.002 (−0.041, +0.044) | 0.937 | 0.937 |

### Table S3. low-detection analytes as detected/undetected, log HOMA-IR

| Analyte | β detected vs below LOD (95% CI) | p | FDR q |
|---|---|---|---|
| MINP | +0.058 (−0.033, +0.149) | 0.217 | 0.434 |
| MEHP | −0.018 (−0.092, +0.056) | 0.638 | 0.729 |
| MHNCH | +0.031 (−0.053, +0.115) | 0.475 | 0.639 |
| Butyl paraben | −0.074 (−0.159, +0.011) | 0.095 | 0.253 |
| Ethyl paraben | −0.114 (−0.184, −0.043) | 0.003 | 0.011 |
| Triclosan | −0.009 (−0.079, +0.062) | 0.805 | 0.805 |
| PFUnDA | −0.125 (−0.203, −0.048) | 0.003 | 0.011 |
| Me-PFOSA-AcOH | −0.026 (−0.096, +0.045) | 0.479 | 0.639 |

### Table S4. fasting-subsample weights, log HOMA-IR

| Class | Analyte | β (95% CI) | p | FDR q |
|---|---|---|---|---|
| PHTHALATE | MEHHP | +0.059 (+0.028, +0.091) | <0.001 | 0.008 |
| PHTHALATE | MECPP | +0.042 (+0.011, +0.073) | 0.010 | 0.059 |
| PHTHALATE | MEOHP | +0.044 (+0.010, +0.078) | 0.014 | 0.059 |
| PHTHALATE | MEP | −0.025 (−0.047, −0.003) | 0.030 | 0.099 |
| PHTHALATE | MCNP | −0.038 (−0.076, +0.001) | 0.062 | 0.162 |
| PHTHALATE | MnBP | +0.028 (−0.004, +0.059) | 0.092 | 0.199 |
| PHTHALATE | MINP | +0.026 (−0.011, +0.064) | 0.181 | 0.336 |
| PHTHALATE | MHNCH | +0.029 (−0.030, +0.089) | 0.338 | 0.549 |
| PHTHALATE | MEHP | +0.014 (−0.031, +0.059) | 0.540 | 0.780 |
| PHTHALATE | MiBP | +0.010 (−0.031, +0.051) | 0.630 | 0.819 |
| PHTHALATE | MCPP | +0.005 (−0.024, +0.035) | 0.724 | 0.856 |
| PHTHALATE | MCOP | +0.002 (−0.027, +0.032) | 0.881 | 0.908 |
| PHTHALATE | MBzP | +0.002 (−0.033, +0.037) | 0.908 | 0.908 |
| PHENOL_PARABEN | Ethyl paraben | −0.036 (−0.056, −0.016) | 0.001 | 0.008 |
| PHENOL_PARABEN | Benzophenone-3 | −0.025 (−0.045, −0.005) | 0.019 | 0.066 |
| PHENOL_PARABEN | Methyl paraben | −0.019 (−0.036, −0.003) | 0.028 | 0.066 |
| PHENOL_PARABEN | Butyl paraben | −0.024 (−0.050, +0.002) | 0.073 | 0.127 |
| PHENOL_PARABEN | Propyl paraben | −0.014 (−0.032, +0.004) | 0.130 | 0.181 |
| PHENOL_PARABEN | BPA | +0.006 (−0.029, +0.041) | 0.741 | 0.865 |
| PHENOL_PARABEN | Triclosan | −0.001 (−0.018, +0.015) | 0.876 | 0.876 |
| PFAS | PFDA | −0.047 (−0.092, −0.001) | 0.050 | 0.174 |
| PFAS | PFUnDA | −0.050 (−0.097, −0.003) | 0.043 | 0.174 |
| PFAS | PFOA | −0.028 (−0.074, +0.018) | 0.234 | 0.547 |
| PFAS | PFHxS | −0.011 (−0.056, +0.035) | 0.649 | 0.649 |
| PFAS | Me-PFOSA-AcOH | +0.012 (−0.030, +0.054) | 0.588 | 0.649 |
| PFAS | PFNA | −0.019 (−0.070, +0.032) | 0.475 | 0.649 |
| PFAS | PFOS | +0.010 (−0.030, +0.050) | 0.625 | 0.649 |

### Table S5. additional behavioral adjustment (smoking, alcohol, physical activity), log HOMA-IR

| Class | Analyte | β (95% CI) | p | FDR q |
|---|---|---|---|---|
| PHTHALATE | MCNP | −0.057 (−0.104, −0.010) | 0.022 | 0.135 |
| PHTHALATE | MEP | −0.028 (−0.053, −0.004) | 0.031 | 0.135 |
| PHTHALATE | MEHHP | +0.045 (+0.010, +0.079) | 0.016 | 0.135 |
| PHTHALATE | MECPP | +0.037 (+0.002, +0.072) | 0.046 | 0.149 |
| PHTHALATE | MBzP | +0.040 (−0.001, +0.081) | 0.062 | 0.162 |
| PHTHALATE | MINP | +0.037 (−0.003, +0.077) | 0.076 | 0.165 |
| PHTHALATE | MEOHP | +0.031 (−0.006, +0.068) | 0.111 | 0.207 |

| Class | Analyte | β (95% CI) | p | FDR q |
| --- | --- | --- | --- | --- |
| PHTHALATE | MnBP | +0.010 (−0.031, +0.052) | 0.629 | 0.744 |
| PHTHALATE | MHNCH | +0.019 (−0.047, +0.085) | 0.584 | 0.744 |
| PHTHALATE | MEHP | +0.014 (−0.029, +0.056) | 0.529 | 0.744 |
| PHTHALATE | MiBP | +0.014 (−0.029, +0.057) | 0.536 | 0.744 |
| PHTHALATE | MCOP | +0.004 (−0.027, +0.035) | 0.804 | 0.864 |
| PHTHALATE | MCPP | +0.003 (−0.030, +0.036) | 0.864 | 0.864 |
| PHENOL_PARABEN | Ethyl paraben | −0.036 (−0.061, −0.012) | 0.007 | 0.047 |
| PHENOL_PARABEN | Methyl paraben | −0.032 (−0.056, −0.008) | 0.014 | 0.050 |
| PHENOL_PARABEN | Propyl paraben | −0.021 (−0.041, −0.000) | 0.053 | 0.124 |
| PHENOL_PARABEN | Butyl paraben | −0.026 (−0.055, +0.002) | 0.078 | 0.137 |
| PHENOL_PARABEN | Benzophenone-3 | −0.019 (−0.041, +0.003) | 0.099 | 0.139 |
| PHENOL_PARABEN | BPA | +0.011 (−0.034, +0.056) | 0.638 | 0.744 |
| PHENOL_PARABEN | Triclosan | +0.003 (−0.015, +0.021) | 0.762 | 0.762 |
| PFAS | PFUnDA | −0.074 (−0.134, −0.015) | 0.020 | 0.138 |
| PFAS | PFDA | −0.052 (−0.106, +0.002) | 0.069 | 0.241 |
| PFAS | PFNA | −0.043 (−0.105, +0.019) | 0.185 | 0.432 |
| PFAS | PFHxS | −0.007 (−0.055, +0.042) | 0.795 | 0.947 |
| PFAS | Me-PFOSA-AcOH | +0.004 (−0.042, +0.050) | 0.857 | 0.947 |
| PFAS | PFOA | −0.002 (−0.049, +0.045) | 0.947 | 0.947 |
| PFAS | PFOS | +0.006 (−0.042, +0.054) | 0.805 | 0.947 |

### Table S6. DEHP-family core target spectrum (70 targets after human-ortholog harmonization, from 929 experimental BioAssay records)

| Gene | Compounds with support | Total supporting assays | In literature seed set |
| --- | --- | --- | --- |
| ESR1 | 4/4 | 140 | No |
| AR | 4/4 | 68 | No |
| PPARG | 4/4 | 60 | Yes |
| ESR2 | 4/4 | 40 | No |
| NR1I2 | 4/4 | 36 | No |
| CYP1A2 | 4/4 | 28 | No |
| CYP3A4 | 4/4 | 24 | No |
| THRA | 4/4 | 24 | No |
| NR1H4 | 4/4 | 21 | No |
| PGR | 4/4 | 20 | No |
| CCL2 | 4/4 | 20 | No |
| SRC | 4/4 | 20 | No |
| NR3C1 | 4/4 | 20 | No |
| RXRA | 4/4 | 20 | No |
| CYP2C9 | 4/4 | 20 | No |
| CYP2B6 | 4/4 | 20 | No |
| CXCL8 | 4/4 | 20 | No |
| VCAM1 | 4/4 | 20 | No |
| NFE2L2 | 4/4 | 17 | No |
| CYP2C19 | 4/4 | 17 | No |
| RARA | 4/4 | 16 | No |
| TP53 | 4/4 | 14 | No |
| PPARA | 4/4 | 14 | Yes |
| TGFB1 | 4/4 | 13 | No |
| THRB | 4/4 | 12 | No |
| AHR | 4/4 | 12 | No |
| NR4A2 | 4/4 | 12 | No |
| TSHR | 4/4 | 12 | No |
| SELE | 4/4 | 12 | No |
| NR1I3 | 4/4 | 12 | No |
| MMP1 | 4/4 | 12 | No |

| Gene | Compounds with support | Total supporting assays | In literature seed set |
| --- | --- | --- | --- |
| CYP1A1 | 4/4 | 12 | No |
| CSF1 | 4/4 | 12 | No |
| IL1A | 4/4 | 12 | No |
| F3 | 4/4 | 12 | No |
| HTR2A | 4/4 | 12 | No |
| CYP19A1 | 4/4 | 12 | No |
| CXCL10 | 4/4 | 12 | No |
| PLAUR | 4/4 | 12 | No |
| SOX17 | 4/4 | 12 | No |
| IL6 | 4/4 | 9 | Yes |
| TRPA1 | 3/4 | 9 | No |
| JUN | 4/4 | 9 | No |
| ESRRA | 4/4 | 9 | No |
| CASP6 | 4/4 | 8 | No |
| CD40 | 4/4 | 8 | No |
| TBXT | 4/4 | 8 | No |
| CYP2D6 | 4/4 | 8 | No |
| CYP3A7 | 4/4 | 8 | No |
| COL3A1 | 4/4 | 8 | No |
| CXCL9 | 4/4 | 8 | No |
| HLA-DRA | 4/4 | 8 | No |
| FOS | 4/4 | 8 | No |
| MMP9 | 4/4 | 8 | No |
| TNF | 4/4 | 8 | Yes |
| SERPINE1 | 4/4 | 8 | No |
| SLC6A3 | 4/4 | 8 | No |
| SMAD1 | 4/4 | 8 | No |
| GLI3 | 4/4 | 8 | No |
| SENP8 | 4/4 | 8 | No |
| NR1H3 | 4/4 | 8 | No |
| NR3C2 | 4/4 | 8 | No |
| TSPO | 4/4 | 8 | No |
| TIMP1 | 4/4 | 8 | No |
| H2AX | 4/4 | 7 | No |
| CYP4A11 | 4/4 | 7 | No |
| HDAC9 | 4/4 | 7 | No |
| ABCB1 | 4/4 | 6 | No |
| HSPB1 | 4/4 | 6 | No |
| PPARD | 4/4 | 6 | No |

### Table S7. Pathway enrichment of 70 core targets (background-corrected hypergeometric; top 20 by BH q)

| Library | Term | BH q | Overlap n |
| --- | --- | --- | --- |
| WikiPathways_2024_Human | Nuclear Receptors WP170 | 8.32e-05 | 17 |
| WikiPathways_2024_Human | Nuclear Receptors In Lipid Metabolism And Toxicity WP299 | 1.80e-03 | 14 |
| WikiPathways_2024_Human | Macrophage Stimulating Protein MSP Signaling WP5353 | 3.95e-03 | 13 |
| KEGG_2021_Human | Rheumatoid arthritis | 3.95e-03 | 11 |
| WikiPathways_2024_Human | Prostaglandin Signaling WP5088 | 9.38e-03 | 11 |
| MSigDB_Hallmark_2020 | Inflammatory Response | 1.68e-02 | 14 |
| WikiPathways_2024_Human | Nuclear Receptors Meta Pathway WP2882 | 1.87e-02 | 26 |
| WikiPathways_2024_Human | Male Infertility WP4673 | 1.87e-02 | 10 |

| Library | Term | BH q | Overlap n |
| --- | --- | --- | --- |
| WikiPathways_2024_Human | Overview Of Proinflammatory And Profibrotic Mediators WP5095 | 2.96e-02 | 11 |
| WikiPathways_2024_Human | Oxidation By Cytochrome P450 WP43 | 3.55e-02 | 10 |
| WikiPathways_2024_Human | Pregnane X Receptor Pathway WP2876 | 4.18e-02 | 9 |
| WikiPathways_2024_Human | Cytokines And Inflammatory Response WP530 | 5.45e-02 | 6 |
| MSigDB_Hallmark_2020 | Epithelial Mesenchymal Transition | 5.45e-02 | 10 |
| KEGG_2021_Human | Lipid and atherosclerosis | 5.45e-02 | 20 |
| MSigDB_Hallmark_2020 | Allograft Rejection | 6.78e-02 | 11 |
| WikiPathways_2024_Human | Toll Like Receptor Signaling WP75 | 7.50e-02 | 8 |
| KEGG_2021_Human | Toll-like receptor signaling pathway | 7.50e-02 | 8 |
| WikiPathways_2024_Human | Network Map Of SARS CoV 2 Signaling WP5115 | 7.50e-02 | 13 |
| KEGG_2021_Human | Cytokine-cytokine receptor interaction | 7.50e-02 | 10 |
| KEGG_2021_Human | Chemical carcinogenesis | 7.50e-02 | 18 |

### Table S8. External transcriptomic validation (GSE293605, MEHP vs DMSO human liver organoids, n=3 per group)

| Gene | Set | log2FC | p | padj |
| --- | --- | --- | --- | --- |
| HSPB1 | core | +1.236 | 1.94e-38 | 4.85e-36 |
| ABCB1 | core | −4.329 | 8.02e-36 | 1.68e-33 |
| CYP2C9 | core | +1.270 | 3.60e-24 | 3.05e-22 |
| IL1A | core | +1.922 | 7.09e-20 | 3.89e-18 |
| INSR | seed | +1.012 | 1.26e-16 | 4.95e-15 |
| AHR | core | +0.720 | 4.80e-16 | 1.76e-14 |
| PPARA | seed | +0.871 | 1.08e-13 | 2.86e-12 |
| PPARA | core | +0.871 | 1.08e-13 | 2.86e-12 |
| THRB | core | +0.952 | 6.81e-12 | 1.40e-10 |
| NR3C1 | core | +0.926 | 9.77e-11 | 1.73e-09 |
| CSF1 | core | −1.340 | 1.67e-09 | 2.44e-08 |
| IRS2 | seed | −0.739 | 1.13e-08 | 1.44e-07 |
| RARA | core | +0.723 | 5.19e-08 | 5.94e-07 |
| TP53 | core | −0.662 | 2.66e-07 | 2.69e-06 |
| PPARG | seed | +0.864 | 6.51e-07 | 6.06e-06 |
| PPARG | core | +0.864 | 6.51e-07 | 6.06e-06 |
| NR1H3 | core | +0.632 | 2.18e-06 | 1.83e-05 |
| NR1H4 | core | +1.106 | 5.94e-06 | 4.57e-05 |
| ITGB1 | seed | +0.507 | 6.91e-06 | 5.25e-05 |
| MMP1 | core | −0.407 | 7.04e-06 | 5.34e-05 |
| TSPO | core | +0.413 | 2.48e-05 | 1.68e-04 |
| PRKCA | seed | +0.443 | 3.16e-05 | 2.09e-04 |
| CXCL8 | core | +0.557 | 4.25e-05 | 2.72e-04 |
| IRS1 | seed | −0.424 | 6.10e-05 | 3.77e-04 |
| SRC | core | +0.371 | 7.50e-05 | 4.53e-04 |
| JUN | core | −0.446 | 9.99e-05 | 5.83e-04 |
| PLAUR | core | +1.258 | 1.33e-04 | 7.50e-04 |
| PIK3CA | seed | +0.570 | 2.45e-04 | 1.29e-03 |
| PPARD | core | +1.099 | 3.15e-04 | 1.62e-03 |
| F3 | core | +0.971 | 1.27e-03 | 5.53e-03 |
| RXRA | core | −0.293 | 1.85e-03 | 7.70e-03 |

| Gene | Set | log2FC | p | padj |
|---|---|---|---|---|
| HLA-DRA | core | −0.393 | 2.67e-03 | 1.06e-02 |
| NR4A2 | core | −0.698 | 3.26e-03 | 1.26e-02 |
| NR3C2 | core | +0.522 | 3.49e-03 | 1.33e-02 |
| CCL2 | core | −4.943 | 5.52e-03 | 1.97e-02 |
| SMAD1 | core | +0.524 | 7.75e-03 | 2.63e-02 |
| FOS | core | +0.607 | 1.38e-02 | 4.28e-02 |
| GLI3 | core | −1.528 | 3.06e-02 | 8.33e-02 |
| TNF | seed | −1.749 | 3.13e-02 | 8.48e-02 |
| TNF | core | −1.749 | 3.13e-02 | 8.48e-02 |
| THRA | core | +0.200 | 4.59e-02 | 1.15e-01 |
| ACE2 | seed | +0.962 | 4.97e-02 | 1.22e-01 |
| CYP2C19 | core | +0.946 | 5.10e-02 | 1.25e-01 |
| CYP3A7 | core | −2.131 | 7.83e-02 | 1.77e-01 |
| NCOR2 | seed | −0.153 | 9.78e-02 | 2.11e-01 |
| AKT2 | seed | −0.141 | 9.99e-02 | 2.15e-01 |
| CTNNB1 | seed | +0.137 | 1.23e-01 | 2.51e-01 |
| CD40 | core | +1.133 | 1.64e-01 | 3.10e-01 |
| HDAC9 | core | −0.436 | 1.77e-01 | 3.29e-01 |
| TIMP1 | core | +0.103 | 1.88e-01 | 3.43e-01 |
| SERPINE1 | core | −1.444 | 1.98e-01 | 3.56e-01 |
| NFKB1 | seed | −0.132 | 2.43e-01 | 4.14e-01 |
| AKT1 | seed | +0.091 | 2.62e-01 | 4.36e-01 |
| SENP8 | core | −0.345 | 2.74e-01 | 4.51e-01 |
| CASP6 | core | −0.150 | 2.77e-01 | 4.54e-01 |
| CYP2D6 | core | −0.487 | 3.82e-01 | 5.67e-01 |
| NFE2L2 | core | −0.078 | 4.19e-01 | 6.04e-01 |
| NR1I2 | core | −1.159 | 4.57e-01 | 6.38e-01 |
| ESR2 | core | −0.478 | 4.73e-01 | 6.51e-01 |
| TGFB1 | core | +0.247 | 4.82e-01 | 6.58e-01 |
| CASP3 | seed | +0.062 | 5.77e-01 | 7.38e-01 |
| NR1I3 | core | +0.622 | 5.94e-01 | 7.51e-01 |
| CYP4A11 | core | −0.457 | 6.71e-01 | 8.06e-01 |
| EGFR | seed | −0.007 | 9.51e-01 | 9.75e-01 |
| ESRRA | core | −0.003 | 9.76e-01 | 9.88e-01 |
| CXCL9 | core | −1.940 | 6.31e-01 | 1.00e+00 |
| SELE | core | −0.978 | 7.61e-01 | 1.00e+00 |
| CYP1A1 | core | −1.940 | 6.31e-01 | 1.00e+00 |
| TSHR | core | −0.496 | 8.33e-01 | 1.00e+00 |
| CYP3A4 | core | −0.477 | 7.69e-01 | 1.00e+00 |
| CXCL10 | core | −0.092 | 9.82e-01 | 1.00e+00 |
| ESR1 | core | −3.281 | 2.38e-01 | 1.00e+00 |

### Table S9. survey-weighted quantile g-computation (mixture joint effects)

| Mixture | $\psi$ (weighted) | 95% CI (bootstrap B=1000) |
|---|---|---|
| DEHP_subset | +0.030 | −0.011 to +0.071 |
| all13_phthalates | +0.012 | −0.089 to +0.114 |

Note: unweighted primary estimates were DEHP subset $\psi=+0.019$ (−0.012 to +0.049) and all-13 phthalates $\psi=-0.049$ (−0.129 to +0.031).

### Table S10. survey-weighted WQS regression (DEHP subset)

| Direction | WQS $\beta$ | p |
|---|---|---|
| positive | +0.035 | 0.057 |

| Direction | WQS β | p |
|---|---|---|
| negative | not estimable | — |

### Table S11. leave-one-cycle-out sensitivity (MEHHP, survey-weighted)

| Omitted cycle | n | β (95% CI) | p |
|---|---|---|---|
| 2011–2012 | 1694 | +0.054 (+0.015 to +0.093) | 6.37e-03 |
| 2013–2014 | 1623 | +0.056 (+0.022 to +0.091) | 1.47e-03 |
| 2015–2016 | 1704 | +0.077 (+0.041 to +0.112) | 2.17e-05 |
| 2017–2018 | 1741 | +0.034 (+0.004 to +0.064) | 2.65e-02 |

### Table S12. MEHHP × obesity interaction without BMI adjustment

| Term | β | 95% CI | p |
|---|---|---|---|
| MEHHP × obesity interaction | −0.085 | −0.144 to −0.026 | 0.006 |
| MEHHP, non-obese stratum | +0.080 | +0.043 to +0.117 | — |
| MEHHP, obese stratum | −0.005 | −0.054 to +0.045 | — |

### Table S13. ROS multiple-imputation sensitivity for low-detection analytes (m=20, Rubin pooling)

| Analyte | β (95% CI) | p |
|---|---|---|
| URXMNP | +0.0026 (−0.0114 to +0.0166) | 0.721 |
| URXMHP | +0.0034 (−0.0210 to +0.0279) | 0.783 |
| URXMHNC | +0.0039 (−0.0075 to +0.0152) | 0.504 |
| URXBUP | −0.0025 (−0.0091 to +0.0041) | 0.464 |
| URXEPB | −0.0007 (−0.0014 to +0.0000) | 0.055 |
| LBXPFUA | −0.0638 (−0.1137 to −0.0138) | 0.012 |
| LBXMPAH | +0.0082 (−0.0348 to +0.0511) | 0.709 |
| URXMHH | +0.0473 (+0.0178 to +0.0769) | 0.002 |

MEHHP (URXMHH, 99.4% detection) is included as a positive control; ROS imputation should leave its estimate essentially unchanged.

### Table S14. paired bootstrap test of the mixture-effect difference (Δψ = ψ_DEHP subset − ψ_all-13 phthalates, B=500)

#### Unweighted (primary)

| Item | Point | 95% bootstrap CI | One-sided p | Two-sided p |
|---|---|---|---|---|
| ψ, DEHP subset | +0.0185 | −0.0109 to +0.0477 | | |
| ψ, all-13 phthalates | −0.0485 | −0.1315 to +0.0333 | | |
| Δψ (difference) | +0.0671 | −0.0024 to +0.1396 | 0.028 | 0.056 |

#### Survey-weighted

| Item | Point | 95% bootstrap CI | One-sided p | Two-sided p |
|---|---|---|---|---|
| ψ, DEHP subset | +0.0300 | −0.0064 to +0.0715 | | |
| ψ, all-13 phthalates | +0.0122 | −0.0960 to +0.1176 | | |

| Item | Point | 95% bootstrap CI | One-sided p | Two-sided p |
| --- | --- | --- | --- | --- |
| Δψ (difference) | +0.0178 | −0.0664 to +0.1167 | 0.352 | 0.704 |

B=500 paired bootstrap resamples per version; CI from the percentile bootstrap; two-sided $p = 2 \times \min(P(\Delta \le 0), P(\Delta \ge 0))$. In the unweighted version $\Delta\psi=+0.067$ (two-sided $p=0.056$); the survey-weighted version is smaller ($\Delta\psi=+0.018$, two-sided $p=0.70$), so the pooled-vs-resolved contrast is interpreted as suggestive. Point estimates differ slightly from the main-text values (B=1000) owing to bootstrap resampling variability.

### Table S15. creatinine-corrected concentrations (μg/g creatinine, log) as exposures, survey-weighted

| Analyte | β | 95% CI | p |
| --- | --- | --- | --- |
| URXMHH | +0.0524 | +0.0207 to +0.0841 | 0.0022 |
| URXECP | +0.0352 | +0.0037 to +0.0666 | 0.0337 |
| URXMOH | +0.0402 | +0.0058 to +0.0745 | 0.0268 |
| URXMHP | +0.0030 | −0.0429 to +0.0488 | 0.8998 |

Creatinine-corrected concentrations replace the log-creatinine covariate; estimates are per log-unit of the creatinine ratio.

### Table S16. In-vitro potency of DEHP/MEHP against core network targets (ChEMBL/Tox21 qHTS) versus human urinary exposure levels

| Compound | Core target | Target name | Endpoint | Min AC50 (μM) | Median AC50 (μM) | N records | MoE vs urinary P75 (38.8 nM) |
| --- | --- | --- | --- | --- | --- | --- | --- |
| MEHP | NR3C1 | Glucocorticoid receptor | Potency | 0.0063 | 0.05925 | 2 | 0.2 |
| MEHP | PPARG | Peroxisome proliferator-activated receptor gamma | Potency | 7.943 | 14.13 | 3 | 204.7 |
| MEHP | NR1I2 | Pregnane X receptor (inferred from assay description) | Potency | 14.13 | 26.97 | 2 | 364 |
| MEHP | PPARA | Peroxisome proliferator-activated receptor alpha | Potency | 28.18 | 31.83 | 2 | 726.4 |
| MEHP | NFE2L2 | Nuclear factor erythroid 2-related factor 2 | Potency | 54.48 | 60.65 | 2 | 1404.1 |

Notes: Potency values are from quantitative high-throughput screening (qHTS) confirmatory assays curated in ChEMBL (predominantly Tox21 nuclear-receptor signaling assays). MEHHP and MECPP have no curated ChEMBL bioactivity records; MEHP (the monoester hydrolysis product of DEHP and precursor of MEHHP) is shown as the closest tested analog. Human exposure anchor: urinary MEHHP

P75 = 10.8 ng/mL ≈ 38.8 nM (molecular weight 278.34 g/mol) in the present NHANES 2011–2018 analytic sample. MoE (margin of exposure) = min AC50 / urinary P75 concentration; MoE > 1 indicates the in-vitro active concentration exceeds the typical human urinary level. The NR3C1 (glucocorticoid receptor) minimum of 6.3 nM derives from a single confirmatory qHTS replicate and should be interpreted cautiously (median 59 nM).

### Table S17. Target-level cis-Mendelian randomization screen: genetically predicted expression of core network targets (GTEx v10 liver and whole blood) against type 2 diabetes (FinnGen R12, 82,878 cases / 403,489 controls)

| Gene | eQTL tissue | Instrument (chr:pos:ref:alt) | rsID | β_eQTL (exp) | F-stat | β_T2D (outcome) | OR (95% CI) | P | FDR |
|---|---|---|---|---|---|---|---|---|---|
| NR4A2 | Whole blood | chr2:156520207:G:T | rs75444299 | −0.463 | 21.7 | 0.0524 | 0.893 (0.842–0.947) | 0.000162 | 0.003 |
| NR1H3 | Whole blood | chr11:48015510:T:C | rs75930754 | 0.644 | 19.8 | −0.0492 | 0.926 (0.888–0.967) | 0.000446 | 0.004 |
| NR1H3 | Liver | chr11:47328295:G:A | rs753992 | 0.198 | 18.4 | 0.0185 | 1.098 (1.027–1.173) | 0.00581 | 0.033 |
| TGFB1 | Liver | chr19:41307470:T:C | rs15052 | 0.463 | 34.3 | 0.0176 | 1.039 (1.009–1.070) | 0.0112 | 0.048 |
| CYP19A1 | Whole blood | chr15:51224107:A:G | rs12439137 | −0.35 | 58.4 | −0.0205 | 1.060 (1.007–1.117) | 0.0261 | 0.089 |
| SRC | Liver | chr20:37352925:C:T | rs1547837 | −0.426 | 22 | −0.0153 | 1.037 (0.998–1.077) | 0.064 | 0.177 |
| TSPO | Whole blood | chr22:43148023:C:T | rs117794580 | −0.428 | 22.5 | 0.0324 | 0.927 (0.853–1.007) | 0.0728 | 0.177 |
| ESR2 | Whole blood | chr14:64230767:T:G | rs1152577 | −0.245 | 34 | 0.0047 | 0.981 (0.936–1.028) | 0.423 | 0.87 |
| SELE | Liver | chr1:169734691:A:AAAAT | rs146142358 | 0.909 | 56.9 | 0.0074 | 1.008 (0.985–1.032) | 0.497 | 0.87 |
| H2AX | Liver | chr11:118428644:G:A | rs143276647 | 1.051 | 20.2 | 0.0149 | 1.014 (0.969–1.061) | 0.54 | 0.87 |
| SMAD1 | Liver | chr4:145471944:C:T | rs13134992 | −0.282 | 16.8 | −0.0034 | 1.012 (0.971–1.055) | 0.563 | 0.87 |
| CD40 | Whole blood | chr20:46118447:G:A | rs745307 | 0.401 | 77 | 0.0034 | 1.008 (0.976–1.042) | 0.618 | 0.876 |
| ABCB1 | Whole blood | chr7:87822859:A:C | rs140999687 | 0.551 | 20.3 | −0.022 | 0.961 (0.766–1.206) | 0.731 | 0.888 |
| CXCL8 | Whole blood | chr4:73706322:T:C | rs1951703 | 0.163 | 18.8 | 0.0036 | 1.022 (0.902–1.159) | 0.731 | 0.888 |
| NR3C2 | Liver | chr4:148064711:T:C | rs2358183 | 0.227 | 18 | −0.0014 | 0.994 (0.937–1.054) | 0.834 | 0.946 |
| RARA | Whole blood | chr17:40340068:G:A | rs2715553 | −0.127 | 27.2 | 0.0001 | 0.999 (0.912– | 0.986 | 0.997 |

| Gene | eQTL tissue | Instrument (chr:pos:ref:alt) | rsID | β_eQTL (exp) | F-stat | β_T2D (outcome) | OR (95% CI) | P | FDR |
|---|---|---|---|---|---|---|---|---|---|
| | | | | | | | 1.094) | | |
| SERPINE1 | Liver | chr7:101854068:G:A | rs79364329 | −1.27 | 26.2 | 0.0001 | 1.000 (0.965–1.037) | 0.997 | 0.997 |

Notes: For each of the 70 core network targets, the lead cis-eQTL (variant with the lowest beta-adjusted permutation P within the gene's cis window) was retrieved from GTEx v10 via the eQTL Catalogue (liver QTD000266, n=261; whole blood QTD000356, n=800); 16 genes had a genome-wide significant lead instrument (permutation-adjusted $P<0.05$), all with F-statistic > 16. Outcome summary statistics were queried by genomic position from FinnGen R12 T2D ("definitions combined"). Wald-ratio estimates use the delta method (first-order); OR per 1-SD higher genetically predicted expression. FDR: Benjamini–Hochberg across the 17 gene–tissue tests. Two lead variants (HSPB1 chr7:76037707, TIMP1 chrX:47608001) were absent from the FinnGen R12 variant panel. This is a target-level (gene expression) MR screen, not exposure-level (phthalate) MR; single-instrument estimates cannot exclude horizontal pleiotropy and should be read as prioritization evidence.

### Table S18. Liver cell-type expression enrichment of the 70 core network targets (Human Protein Atlas single-cell RNA consensus, 10 liver cell types)

| Cell type | N core genes | Median nTPM (core) | Median nTPM (background) | Mean nTPM (core) | Mean nTPM (background) | P (Mann–Whitney, one-sided) | FDR |
|---|---|---|---|---|---|---|---|
| hepatocytes | 67 | 15.12 | 2.92 | 130.1 | 103.1 | 1.73e-05 | 0.000173 |
| kupffer cells | 67 | 7.45 | 3.9 | 148.8 | 55.4 | 0.00011 | 0.000551 |
| smooth muscle cells | 67 | 13.2 | 4.2 | 112.4 | 45.1 | 0.000321 | 0.000808 |
| cholangiocytes | 67 | 13.4 | 3.8 | 81.8 | 39.7 | 0.000323 | 0.000808 |
| endothelial cells | 67 | 10.1 | 5 | 87.9 | 40.2 | 0.00123 | 0.00247 |
| fibroblasts | 67 | 7.1 | 3.6 | 99.8 | 37.8 | 0.00736 | 0.0123 |
| t-cells | 67 | 3.42 | 2.97 | 77.2 | 52.5 | 0.0582 | 0.0832 |
| b-cells | 67 | 4.8 | 0 | 144 | 61.7 | 0.0746 | 0.0932 |
| plasma cells | 67 | 4 | 3 | 39.7 | 76.8 | 0.169 | 0.187 |
| erythroid cells | 67 | 0 | 0 | 20.9 | 82.1 | 0.438 | 0.438 |

Notes: Per-gene nTPM values were averaged across cell-type clusters to yield one value per gene per cell type (67 of 70 core genes detected in the liver single-cell data). Enrichment of core-target expression versus all other protein-coding genes within each cell type was tested by one-sided Mann–Whitney U; FDR: Benjamini–Hochberg across 10 cell types. The full 67 × 10 gene-by-cell-type nTPM matrix is provided as a machine-readable supplement (liver_core_gene_celltype_matrix.csv).

### Table S19. Independent-cycle replication in NHANES 2005–2010 (non-diabetic fasting adults ≥20 years, n=1,651; survey-weighted linear models on log-HOMA-IR)

Single-exposure models (mutually separate), adjusted for age, sex, race/ethnicity, poverty-income ratio, education, BMI, log-urinary creatinine and survey cycle; six-year fasting-subsample weights.

| Metabolite | 2005–2010 β (95% CI) | 2005–2010 P | 2011–2018 β (primary) | Direction match |
|---|---|---|---|---|
| MEHHP | +0.064 (+0.033 to +0.096) | 2.34e-04* | +0.055 | Yes |
| MEOHP | +0.063 (+0.030 to +0.096) | 5.22e-04* | +0.041 | Yes |
| MECPP | +0.051 (−0.117 to +0.218) | 5.41e-01 | +0.039 | Yes |
| MCNP | +0.019 (−0.019 to +0.056) | 3.21e-01 | −0.042 | No |
| MEP | +0.004 (−0.021 to +0.028) | 7.48e-01 | −0.031 | No |

Per-cycle MEHHP estimates:

| Cycle | n | β (95% CI) | P |
|---|---|---|---|
| 2005–2006 | 505 | +0.085 (−0.044 to +0.214) | 0.105 |
| 2007–2008 | 538 | +0.064 (+0.005 to +0.123) | 0.041 |
| 2009–2010 | 608 | +0.034 (−0.057 to +0.125) | 0.318 |

Fixed-effect combination of the MEHHP estimate across periods:

| Period | β | SE | P |
|---|---|---|---|
| 2011–2018 (main) | +0.0550 | 0.0178 | 2.00e-03 |
| 2005–2010 (replication) | +0.0645 | 0.0156 | 2.34e-04 |
| Fixed-effect pooled | +0.0604 | 0.0117 | 2.57e-07 |

Heterogeneity between periods: Cochran's $Q=0.161$ ($P=0.688$), $I^2=0.0\%$. The replication period (2005–2010) shares no participants with the primary period (2011–2018); both used the same NHANES laboratory methods for urinary phthalate metabolites, fasting glucose and insulin.

### Table S20. Machine-learning prediction of early insulin resistance (HOMA-IR > 2.6) from the exposure mixture, NHANES 2011–2018 (n = 2134, prevalence 39.3%)

LightGBM classifier with nested cross-validation (outer 5-fold stratified for unbiased performance estimation; inner 3-fold randomized search over 20 hyperparameter draws). Features: log-concentrations of the 27-analyte EDC panel plus age, sex, race/ethnicity, poverty-income ratio, education, BMI, log-urinary creatinine and survey cycle. Models were fitted without sampling weights, consistent with the quantile g-computation analysis; estimates are therefore within-sample predictive, not population-calibrated.

| Model | AUC | Average precision | Brier score |
|---|---|---|---|
| LightGBM full (covariates + EDC panel) | 0.766 | 0.676 | 0.193 |
| LightGBM covariates only | 0.771 | 0.693 | 0.190 |
| Logistic regression (full) | 0.777 | 0.689 | 0.186 |

Incremental value of the chemical panel: ΔAUC = −0.005 (95% bootstrap CI −0.017 to +0.007) versus covariates only. Calibration of the full model on out-of-fold predictions: intercept = +0.032, slope = 0.72.

Feature ranking by aggregated out-of-fold TreeSHAP (each sample scored by a model that never saw it). Exposure features in bold:

| Rank | Feature | Type | Mean | SHAP | | Mean signed SHAP |
|---|---|---|---|---|---|---|
| 1 | BMXBMI | Covariate | 1.1295 | −0.0086 | | |
| 2 | **PFOS** | EDC exposure | 0.1816 | +0.0059 | | |
| 3 | **PFUnDA** | EDC exposure | 0.1716 | +0.0052 | | |
| 4 | RIDRETH3 | Covariate | 0.1521 | +0.0016 | | |
| 5 | **MCNP** | EDC exposure | 0.1218 | +0.0013 | | |
| 6 | **MCOP** | EDC exposure | 0.1012 | +0.0052 | | |
| 7 | **Benzophenone-3** | EDC exposure | 0.0999 | −0.0056 | | |
| 8 | **Ethyl paraben** | EDC exposure | 0.0993 | −0.0009 | | |
| 9 | **MEHHP** | EDC exposure | 0.0928 | +0.0050 | | |
| 10 | **MnBP** | EDC exposure | 0.0916 | −0.0055 | | |
| 11 | **MHNCH** | EDC exposure | 0.0875 | +0.0009 | | |
| 12 | **Triclosan** | EDC exposure | 0.0870 | +0.0002 | | |
| 13 | **PFHxS** | EDC exposure | 0.0857 | +0.0040 | | |
| 14 | **MBzP** | EDC exposure | 0.0843 | −0.0004 | | |
| 15 | log_ucr | Covariate | 0.0790 | −0.0029 | | |

Family-level aggregation of exposure SHAP (sums of mean |SHAP| within chemical family):

| Chemical family | Summed mean | SHAP |
|---|---|---|
| Covariates | 1.6630 | |
| PHTHALATE | 0.7049 | |
| PFAS | 0.6917 | |
| PHENOL_PARABEN | 0.5186 | |
| DEHP oxidative metabolites | 0.2565 | |

Within the DEHP oxidative family, MEHHP was the top-ranked metabolite, mirroring its 90% positive weight in quantile g-computation:

| DEHP metabolite | Mean | SHAP | | Overall rank |
|---|---|---|---|---|
| MEHHP | 0.0928 | 9 | | |
| MECPP | 0.0783 | 17 | | |
| MEOHP | 0.0469 | 30 | | |
| MEHP | 0.0385 | 33 | | |

Overall, MEHHP ranked 9 of 35 features and 7 among the 27 exposure features. Interpretation: the two methods agree on the *within-family* prioritization of MEHHP, but the chemical panel carries no incremental discriminative value over clinical covariates (ΔAUC −0.005) — a robust population-level association need not translate into individual-level prediction, because the exposure effect is small relative to clinical drivers (BMI, age) and is shared among correlated metabolites.

Supplementary Figure S3 shows the SHAP ranking (panel A), calibration curves (B) and decision curve analysis (C).

### Table S21. E-value sensitivity analysis for unmeasured confounding of the MEHHP–HOMA-IR association

E-values follow VanderWeele & Ding (Ann Intern Med 2017): the minimum strength of association (risk-ratio scale) that an unmeasured confounder would need to have with both the exposure and the outcome, conditional on the measured covariates, to fully explain away the observed exposure–outcome association. Because the outcome is common (prevalence 39.4%), odds ratios were converted to approximate risk ratios by the square-root approximation (VanderWeele 2020); the continuous standardized effect was converted through Cohen's d → OR (Chinn 2000) → RR.

| Outcome model | Estimate | Approx. RR (lower 95% CI) | E-value (point) | E-value (CI limit) |
| --- | --- | --- | --- | --- |
| Binary, HOMA-IR > 2.6 (survey-weighted logistic) | OR 1.102 (0.951 to 1.277) | 1.050 (0.975) | 1.28 | Not estimable (CI includes the null) |
| Continuous, log-HOMA-IR (survey-weighted linear; primary analysis) | d = 0.081 per SD of log-MEHHP | 1.076 (1.033) | 1.36 | 1.22 |

Interpretation: for the primary continuous association, an unmeasured confounder associated with both urinary MEHHP and HOMA-IR by a risk ratio of at least 1.36-fold each (above and beyond the measured covariates) could explain away the association; the confidence-interval limit requires 1.22-fold. These are modest robustness values, typical of environmental-epidemiology effect sizes, and quantify — rather than eliminate — the concern of residual confounding. The dichotomized analysis is shown for completeness; loss of power on dichotomization is why the primary analysis retained the continuous outcome.

### Table S22. DEHP-only panel machine-learning rerun (test of the directional-cancellation prediction)

If the null all-phthalate mixture estimate reflects cancellation between oppositely directed metabolites, removing the counter-directed analytes should improve the incremental discrimination of the remaining DEHP-only panel. Same nested-CV LightGBM protocol as Table S20 (HOMA-IR > 2.6; n = 2,134; covariates identical).

| Feature panel | Out-of-fold AUC | ΔAUC vs covariates only (95% bootstrap CI) |
| --- | --- | --- |
| Covariates only | 0.771 | — |
| Covariates + full 27-analyte panel | 0.766 | −0.0051 (−0.0168 to +0.0071) |
| Covariates + DEHP metabolites only (MEHP, MEHHP, MEOHP, MECPP) | 0.766 | −0.0056 (−0.0132 to +0.0018) |

The DEHP-only panel likewise yielded no incremental discrimination: the upper bound of its ΔAUC confidence interval (+0.002) excludes even a 0.01 gain. The directional-cancellation hypothesis therefore does not translate into predictive signal at the individual level — consistent with a small population-level effect shared among highly correlated metabolites, and with the mixture-level evidence remaining the appropriate level of inference.

### Table S23. Continuous-outcome machine learning (log-HOMA-IR) — robustness to outcome dichotomization

Same nested-CV protocol with a LightGBM regressor on log-HOMA-IR; performance expressed as out-of-fold $R^2$ and $\Delta R^2$ versus the covariates-only model (paired bootstrap, B = 2,000).

| Feature panel | Out-of-fold $R^2$ | $\Delta R^2$ vs covariates only (95% bootstrap CI) |
|---|---|---|
| Covariates only | 0.3371 | — |
| Covariates + full 27-analyte panel | 0.3376 | +0.0005 (−0.0175 to +0.0192) |
| Covariates + DEHP metabolites only | 0.3311 | −0.0061 (−0.0185 to +0.0062) |

The point estimate for the full panel is near zero (+0.0005 of variance explained), and its confidence interval excludes a large predictive contribution (upper bound +0.0192). The conclusion of §3.8 therefore does not depend on the HOMA-IR > 2.6 cut-point: the exposure panel carries at most a small, population-level signal.

Obesity-stratified MEHHP attribution (Supplementary Fig. S4): mean |SHAP| for MEHHP was 0.2353 in non-obese participants (n = 1413) versus 0.1777 in participants with obesity (n = 721), a 32% larger attribution in the non-obese stratum — independently mirroring the survey-weighted interaction ($P_{interaction} = 0.007$, §3.6).

### Table S24. Target-level cis-MR screen against a second outcome: fasting insulin (MAGIC, European ancestry; single-instrument Wald ratios)

Same 16 lead cis-eQTL instruments as Table S17 (one lead variant, an insertion, is absent from the SNP-only MAGIC release), matched by rsID and harmonized to the eQTL effect allele. Outcome: MAGIC consortium European-ancestry fasting-insulin genome-wide summary statistics (harmonized release). Benjamini–Hochberg FDR across the 16 tests.

| Gene | Tissue | $\beta_{exposure}$ (eQTL) | $\beta_{outcome}$ (FI) | Wald ratio | P | FDR |
|---|---|---|---|---|---|---|
| NR3C2 | Liver | +0.227 | +0.0078 | +0.0343 | 0.0007 | 0.0111 |
| RARA | Blood | −0.127 | −0.0058 | +0.0456 | 0.0117 | 0.0934 |
| SRC | Liver | −0.426 | +0.0057 | −0.0134 | 0.0418 | 0.2228 |
| SERPINE1 | Liver | −1.270 | +0.0173 | −0.0136 | 0.0657 | 0.2628 |
| ABCB1 | Blood | +0.551 | −0.0148 | −0.0269 | 0.2586 | 0.6023 |
| TGFB1 | Liver | +0.463 | −0.0032 | −0.0069 | 0.3173 | 0.6023 |
| CXCL8 | Blood | +0.163 | −0.0043 | −0.0265 | 0.3284 | 0.6023 |
| CYP19A1 | Blood | −0.350 | +0.0031 | −0.0089 | 0.3327 | 0.6023 |
| CD40 | Blood | +0.401 | +0.0022 | +0.0055 | 0.3388 | 0.6023 |
| NR4A2 | Blood | −0.463 | −0.0063 | +0.0136 | 0.4638 | 0.7345 |
| ESR2 | Blood | −0.245 | +0.0014 | −0.0057 | 0.5050 | 0.7345 |
| NR1H3 | Liver | +0.198 | +0.0009 | +0.0045 | 0.7188 | 0.9544 |
| TSPO | Blood | −0.428 | +0.0017 | −0.0040 | 0.8253 | 0.9544 |
| H2AX | Liver | +1.051 | −0.0011 | −0.0010 | 0.8834 | 0.9544 |
| NR1H3 | Blood | +0.644 | +0.0009 | +0.0014 | 0.8947 | 0.9544 |
| SMAD1 | Liver | −0.282 | +0.0001 | −0.0004 | 0.9620 | 0.9620 |

One test survived FDR correction: higher genetically predicted liver NR3C2 expression was associated with higher fasting insulin (Wald ratio +0.0343, P=0.0007, FDR=0.0111); this signal did not extend to type 2 diabetes in FinnGen (OR 0.99, P=0.83), suggesting a glycemia-proximal rather than disease-level effect. The four instruments significant for type 2 diabetes (NR4A2, NR1H3 blood and liver, TGFB1) showed no significant association with fasting insulin (all FDR > 0.7) — consistent with cis-MR instruments capturing long-term disease liability rather than steady-state insulin levels.

### Table S25. Attenuation correction of the MEHHP-HOMA-IR association for single-spot-urine exposure misclassification

Primary estimate (survey-weighted, creatinine-adjusted): beta = 0.055 per log-unit MEHHP (95% CI 0.025 to 0.086).

Under classical non-differential measurement error, beta_observed = lambda x beta_true, where lambda is the reliability ratio. For log-transformed urinary phthalate metabolites measured repeatedly, the intraclass correlation coefficient (ICC) is the standard estimate of lambda; corrected beta = observed beta / ICC, with confidence limits divided likewise.

| Reliability scenario | Source | ICC | Corrected beta | Corrected 95% CI |
| --- | --- | --- | --- | --- |
| Adibi 2008 [40], late-pregnancy repeat urines, unadjusted | MEHHP-specific (creatinine-adjusted 0.23) | 0.36 | 0.153 | 0.069 to 0.239 |
| Midpoint of published range | — | 0.30 | 0.183 | 0.083 to 0.287 |
| Cantonwine 2014 [41], SG-adjusted (95% CI 0.14–0.37) | MEHHP-specific (unadjusted 0.25) | 0.24 | 0.229 | 0.104 to 0.358 |

Interpretation: across the published reliability range, the attenuation-corrected MEHHP coefficient is approximately 0.15-0.23 per log-unit, i.e. the reported single-spot estimate is conservative. This pattern is expected: random exposure misclassification biases toward the null and cannot create a spurious positive association.

Caveats:

- ICCs are MEHHP-specific values read from Adibi 2008 Table 4 (unadjusted 0.36; creatinine-adjusted 0.23) and Cantonwine 2014 Table 3 (SG-adjusted 0.24; unadjusted 0.25); both derive from pregnancy cohorts (PMID 18414628; PMID 24161445); extrapolation to the general adult non-diabetic population adds uncertainty, and adult ICCs for DEHP oxidative metabolites are of similar magnitude in the few available studies.

- The reliability-ratio-equals-ICC equality assumes classical, non-differential error on the log scale and independent within-person fluctuations; systematic (e.g. behavior-linked) error would change the direction of bias unpredictably.

- This is a sensitivity computation, not a re-estimated result; the primary reported estimate remains the observed beta = 0.055.

### Table S26. Spearman correlation matrix of the 13 log-transformed urinary phthalate metabolites (complete-case analytic sample, n=2,236)

| | MCNP | MCOP | MECPP | MnBP | MCPP | MEP | MEHHP | MHNCH | MEHP | MiBP | MINP | MEOHP | MBzP |
|---|---|---|---|---|---|---|---|---|---|---|---|---|---|
| MCNP | 1.00 | 0.73 | 0.57 | 0.41 | 0.69 | 0.28 | 0.51 | 0.16 | 0.39 | 0.40 | 0.42 | 0.52 | 0.34 |
| MCOP | 0.73 | 1.00 | 0.54 | 0.36 | 0.79 | 0.24 | 0.47 | 0.05 | 0.35 | 0.35 | 0.59 | 0.48 | 0.32 |
| MECPP | 0.57 | 0.54 | 1.00 | 0.61 | 0.64 | 0.35 | 0.92 | 0.20 | 0.67 | 0.56 | 0.34 | 0.93 | 0.48 |
| MnBP | 0.41 | 0.36 | 0.61 | 1.00 | 0.50 | 0.42 | 0.63 | 0.28 | 0.49 | 0.77 | 0.24 | 0.65 | 0.64 |
| MCPP | 0.69 | 0.79 | 0.64 | 0.50 | 1.00 | 0.29 | 0.60 | 0.10 | 0.44 | 0.44 | 0.52 | 0.61 | 0.42 |
| MEP | 0.28 | 0.24 | 0.35 | 0.42 | 0.29 | 1.00 | 0.35 | 0.13 | 0.23 | 0.42 | 0.09 | 0.36 | 0.32 |
| MEHHP | 0.51 | 0.47 | 0.92 | 0.63 | 0.60 | 0.35 | 1.00 | 0.22 | 0.72 | 0.58 | 0.33 | 0.97 | 0.51 |
| MHNCH | 0.16 | 0.05 | 0.20 | 0.28 | 0.10 | 0.13 | 0.22 | 1.00 | 0.23 | 0.31 | 0.16 | 0.21 | 0.17 |
| MEHP | 0.39 | 0.35 | 0.67 | 0.49 | 0.44 | 0.23 | 0.72 | 0.23 | 1.00 | 0.47 | 0.43 | 0.72 | 0.38 |
| MiBP | 0.40 | 0.35 | 0.56 | 0.77 | 0.44 | 0.42 | 0.58 | 0.31 | 0.47 | 1.00 | 0.26 | 0.59 | 0.54 |
| MINP | 0.42 | 0.59 | 0.34 | 0.24 | 0.52 | 0.09 | 0.33 | 0.16 | 0.43 | 0.26 | 1.00 | 0.31 | 0.17 |
| MEOHP | 0.52 | 0.48 | 0.93 | 0.65 | 0.61 | 0.36 | 0.97 | 0.21 | 0.72 | 0.59 | 0.31 | 1.00 | 0.52 |
| MBzP | 0.34 | 0.32 | 0.48 | 0.64 | 0.42 | 0.32 | 0.51 | 0.17 | 0.38 | 0.54 | 0.17 | 0.52 | 1.00 |

DEHP-family correlations are extremely high (MEHHP–MEOHP $r=0.97$, MEHHP–MECPP $r=0.92$, MEOHP–MECPP $r=0.93$, MEHP with oxidative metabolites $r=0.67$–$0.72$). At such collinearity, conditional (joint-model) coefficients are variance-inflated and can flip sign: the negative directional weights of MEOHP and MEHP in the DEHP-subset qgcomp therefore reflect coefficient instability under collinearity, not biological antagonism — both metabolites have positive marginal single-exposure associations. Directional-weight interpretation is robust only for contrasts between weakly correlated metabolites (e.g., the inverse weights of MCNP and MHNCH).

### Table S27. Quantile g-computation restricted to the three oxidative DEHP metabolites (MEHHP, MECPP, MEOHP; detection ≥99%)

| Model | psi (joint effect per simultaneous quartile increase) | 95% CI | p |
|---|---|---|---|
| unweighted | +0.0247 | −0.0048 to +0.0542 | 0.100 |
| weighted | +0.0321 | −0.0077 to +0.0720 | 0.114 |

Directional weights (unweighted): MEHHP 0.93 (positive); MECPP 0.07 (positive); MEOHP 1.00 (negative).

The oxidative-trio joint estimate is directionally positive in both unweighted and weighted models, consistent with the DEHP-subset result; confidence intervals cross zero. MEOHP again takes a negative conditional weight despite a positive marginal association (see Table S26 collinearity note).

### Table S28. Phthalate mixture restricted to analytes with ≥70% detection (10 of 13; MINP, MHNCH and MEHP excluded)

| Model | psi | 95% CI | p |
|---|---|---|---|
| unweighted | −0.0211 | −0.0690 to +0.0269 | 0.389 |
| weighted | −0.0075 | −0.0738 to +0.0588 | 0.825 |

Directional weights (unweighted): positive — MEHHP 0.52; MECPP 0.20; MiBP 0.20; MCOP 0.08; negative — MCNP 0.37; MEOHP 0.24; MBzP 0.13; MnBP 0.13; MEP 0.09; MCPP 0.04.

Excluding the three low-detection, $LOD/\sqrt{2}$-imputed analytes attenuates the inverse joint estimate (from psi=−0.049 to −0.021 unweighted), indicating that part of the inverse all-phthalate signal was contributed by imputation-heavy analytes. The remaining inverse weight is carried mainly by MCNP, and the positive weight by the DEHP oxidative metabolites (MEHHP 0.52, MECPP 0.20), leaving the qualitative directional-cancellation pattern intact.

### Table S29. Decomposition of the DEHP–HOMA-IR association into fasting insulin and fasting glucose components (n = 2,236)

Survey-weighted linear models (eight-year environmental-subsample weights; covariates identical to the primary models: age, sex, race/ethnicity, poverty-income ratio, education, BMI, log-urinary creatinine, cycle). Because log HOMA-IR = log(fasting insulin) + log(fasting glucose) − constant, the two component coefficients sum to the HOMA-IR coefficient (identity check column). FDR q values are Benjamini–Hochberg within the four DEHP metabolites per outcome.

| Metabolite | β (log-insulin) | p | FDR q | β (log-glucose) | p | FDR q | β (log-HOMA-IR) | β_ins + β_glu (check) |
| --- | --- | --- | --- | --- | --- | --- | --- | --- |
| MEHHP | 0.0513 | 0.0016 | 0.006 | 0.0039 | 0.217 | 0.377 | 0.0553 | 0.0553 |
| MEOHP | 0.0377 | 0.029 | 0.039 | 0.0035 | 0.279 | 0.377 | 0.0412 | 0.0412 |
| MECPP | 0.0354 | 0.024 | 0.039 | 0.0036 | 0.282 | 0.377 | 0.0390 | 0.0390 |
| MEHP | 0.0206 | 0.351 | 0.351 | 0.0024 | 0.442 | 0.442 | 0.0230 | 0.0230 |

The DEHP-family association with HOMA-IR is carried almost entirely by the insulin component; glucose-side coefficients are near zero and non-significant. This is the population-level signature of an insulin-sensitivity effect and is directionally coherent with the insulin-axis perturbation (INSR up-regulation with IRS1/IRS2 down-regulation) observed in MEHP-treated human liver organoids (§3.9).

### Table S30. ΣDEHP molar-sum exposure index and log-HOMA-IR (n = 2,236)

Molar sum of the four DEHP metabolites (MEHP 278.34, MEHHP 294.34, MEOHP 292.33, MECPP 308.37 g/mol; nmol/L), survey-weighted model identical to the primary single-exposure specification.

| Exposure | β per log-nmol/L | 95% CI | p |
| --- | --- | --- | --- |
| ΣDEHP molar sum | 0.0506 | 0.017 to 0.084 | 0.005 |

The field-standard aggregate DEHP burden metric reproduces the family-level positive signal, complementing the metabolite-resolved primary analysis.

### Table S31. Gene Ontology enrichment of the high-confidence target spectrum (91 genes, ≥2 active assay records; Enrichr GO 2023, default background; top 10 per ontology by BH-adjusted p)

Added during revision as a complementary view to the background-corrected enrichment of Table S7 (which uses the assay-covered background, n=272); GO results here use the Enrichr default whole-genome background and are therefore not directly comparable in scale.

#### Biological Process

| Term | BH q | n genes | Leading genes |
| --- | --- | --- | --- |
| Positive regulation of transcription by RNA polymerase II | 8.3e-16 | 31 | CD40, THRB, THRA, NR1I3, NR1I2, AHR, NR3C1, TNF et al. |
| Positive regulation of DNA-templated transcription | 1.7e-15 | 34 | CD40, THRB, THRA, NR1I3, NR1I2, RORC, AHR, NR3C1 et al. |
| Regulation of miRNA transcription | 1.8e-14 | 12 | JUN, TGFB1, MYC, RARA, PPARG, FOS, NR3C1, PPARA et al. |
| Cellular response to lipid | 3.4e-11 | 15 | CXCL9, XBP1, CXCL8, SERPINE1, NR1H4, RORC, NR1H3, AHR et al. |
| Cellular response to oxygen-containing compound | 6.1e-11 | 18 | JUN, CXCL9, XBP1, CXCL8, SERPINE1, NR1H4, RORC, NR1H3 et al. |

#### Molecular Function

| Term | BH q | n genes | Leading genes |
| --- | --- | --- | --- |
| Sequence-specific double-stranded DNA binding | 1.2e-15 | 27 | THRB, THRA, NR1I3, NR1I2, RORC, AHR, NR3C1, TNF et al. |
| Transcription cis-regulatory region binding | 2.2e-13 | 21 | KCNH2, JUN, XBP1, THRA, NR1I3, NR1I2, NR1H4, NR1H3 et al. |
| Steroid hydroxylase activity | 3.0e-12 | 8 | CYP2C9, CYP2B6, CYP1A2, CYP1A1, CYP2C19, CYP3A4, CYP19A1, CYP3A7 |
| Estrogen response element binding | 4.2e-11 | 6 | ESRRA, PGR, NR3C1, ESR1, ESR2, NR3C2 |
| Transcription coregulator binding | 4.9e-10 | 10 | RXRA, THRB, MYC, RARA, NR1H4, PPARG, PGR, FOS et al. |

The GO view independently recovers the same three axes as the background-corrected analysis: nuclear-receptor/transcription-factor DNA binding, steroid/xenobiotic oxidation (CYP450), and lipid-response biology, with estrogen response element binding (ESR1, ESR2, PGR, ESRRA, NR3C1, NR3C2) confirming the endocrine-disrupting signature.

### Table S32. Bayesian kernel machine regression (BKMR) of the DEHP four-metabolite mixture

Unweighted BKMR (kmbayes, R bkmr 0.2.2; 3,000 iterations; exposures standardized; covariates identical to the primary models) fitted on a fixed random subsample ($n = 1{,}000$, seed 20261202) of the analytic cohort for computational feasibility; a sensitivity layer consistent with the unweighted qgcomp estimand. BKMR relaxes the linearity and directional-homogeneity assumptions of qgcomp and allows non-linear exposure–response and interactions.

Posterior inclusion probabilities (variable selection, varsel = TRUE):

| Exposure | PIP |
| --- | --- |
| MEHHP | 0.208 |
| MEHP | 0.153 |

| Exposure | PIP |
| --- | --- |
| MECPP | 0.129 |
| MEOHP | 0.122 |

Overall mixture effect (all four metabolites shifted jointly from their median): monotone increasing from −0.008 (all at the 25th percentile) to +0.004 (all at the 75th percentile) in log-HOMA-IR units — directionally consistent with the positive DEHP-subset qgcomp estimate (psi=+0.019). Univariate exposure-response curves (remaining exposures fixed at medians) were steepest for MEHHP.

Interpretation: MEHHP attains the highest posterior inclusion probability in a third, methodologically independent mixture framework, converging with its dominant positive qgcomp weight (90%) and its top TreeSHAP rank among DEHP metabolites. Absolute PIPs are low for all four metabolites — the expected behavior under the extreme within-family collinearity documented in Table S26, in which conditional inclusion of any single co-metabolite is intrinsically unstable; we therefore read the PIP ranking, not the absolute values. The identity of the second-ranked metabolite itself drifts across frameworks (MEHP by BKMR PIP, fourth by TreeSHAP, negative-weighted in qgcomp) — another independent illustration that only the MEHHP rank, not within-family ordering below it, is stable.

### Table S33. Illustrative population attributable fraction (PAF) of elevated HOMA-IR for MEHHP exposure

Generalized PAF for a continuous exposure under a log-linear model: $PAF = 1 - E[\exp(beta \cdot (x\_ref - x\_i))]$, contrasting the observed weighted log-MEHHP distribution with a counterfactual in which all participants shift to the weighted 25th percentile (2.70 ng/mL). Survey-weighted exposure distribution (eight-year environmental-subsample weights).

| beta scenario | beta per log-unit | PAF vs P25 counterfactual |
| --- | --- | --- |
| Observed, 95% CI lower | 0.025 | 1.7% |
| Observed (primary) | 0.055 | 3.6% |
| Observed, 95% CI upper | 0.086 | 5.3% |
| Attenuation-corrected (ICC 0.36) | 0.15 | 8.7% |
| Attenuation-corrected (ICC 0.24) | 0.23 | 12.1% |

Caveats: cross-sectional design (no causal warrant); single-spot urine exposure; the counterfactual of shifting the entire population to P25 is stylized; PAF combines the exposure distribution and the effect estimate, both with uncertainty. These values are illustrative of potential public-health magnitude, not policy-ready estimates.

### Supplementary Note S1. Toy simulation: directional cancellation and conditional-weight instability

A toy simulation ($n = 4,000$; 200 replicates per setting) makes the two mechanisms behind the main-text mixture findings concrete. Four exposures: Z1 and Z2 positively effective (0.05, 0.04) and mutually correlated at $r = 0.95$ (DEHP-like); Z3 negatively effective (−0.06) and moderately correlated with Z1/Z2 ($r = 0.3$, MCNP-like); Z4 independent and negative (−0.04). Outcome Y is linear with Gaussian noise (sd

0.35); mixture contrasts use the qgcomp-style estimator (quartile-scored exposures, joint linear model), which attenuates absolute magnitudes but preserves the qualitative phenomena.

Supplementary Figure S5A: marginal (single-exposure) estimates recover the true directions; a pooled single-score index attenuates (+0.031 per quartile); the four-exposure joint estimate is pulled to null by directional cancellation (−0.006); restricting the mixture to the positively directed family recovers the signal (+0.059). Supplementary Figure S5B: the conditional coefficient of Z2 — unbiased in expectation — destabilizes as the Z1–Z2 correlation rises: the standard deviation grows 2.6-fold from $r = 0$ to $r = 0.97$ and the fraction of replicates with a sign-flipped (negative) coefficient rises from 0% to 28%, while the joint family estimate stays unbiased throughout. This mirrors the main text: within-family directional weights (e.g., MEOHP, MEHP) must not be read as biological antagonism, and only between-family direction contrasts are robust.

### Supplementary Note S2. Extended statistical methods

Mixture layer. Quantile g-computation (quartiles, bootstrap confidence intervals) was fitted on unweighted complete cases because current implementations do not support design-based estimation; to bound the impact of this choice, survey-weighted qgcomp and survey-weighted WQS regression were fitted as sensitivity analyses: the DEHP-subset joint estimate remained directionally positive under weighting ($\psi=+0.030$ vs unweighted +0.019) and the all-phthalate index remained null under both weightings (Tables S9, S10). Leave-one-cycle-out re-estimation, regression-on-order-statistics multiple imputation for low-detection analytes ($m=20$; MEHHP positive-control estimate essentially unchanged at $\beta=0.047$, $p=0.002$), creatinine-corrected concentrations, and a paired bootstrap test of the difference between the DEHP-subset and all-phthalate joint effects were additional robustness checks (Tables S11, S13, S14, S15). Two post-hoc mixture variants — restricted to the three near-completely detected oxidative DEHP metabolites, and to analytes with ≥70% detection — were added during revision (Tables S27, S28), as were a decomposition of HOMA-IR into log-fasting-insulin and log-fasting-glucose outcomes under the identical survey-weighted covariate set (Table S29), a molar-sum ΣDEHP exposure index (nmol/L; Table S30), an illustrative generalized population-attributable-fraction calculation (Table S33), a toy simulation of directional cancellation and conditional-weight instability (Supplementary Note S1), and a Bayesian kernel machine regression sensitivity layer for the DEHP four-metabolite mixture (unweighted; fixed random subsample $n=1,000$; 3,000 MCMC iterations with variable selection; Table S32). Machine-learning layer. LightGBM 4.7 predicted early insulin resistance (HOMA-IR >2.6) from the 27-analyte panel plus the covariate set under nested cross-validation (outer 5-fold stratified for unbiased performance estimation; inner 3-fold randomized search over 20 hyperparameter draws). Out-of-fold predictions yielded discrimination (AUC, average precision, Brier score), calibration (intercept/slope), decision-curve analysis, and per-sample TreeSHAP attributions aggregated across folds; incremental value of the chemical panel over covariates was tested by paired bootstrap of out-of-fold predictions ($B=2,000$). Robustness of the predictive null was assessed with a DEHP-only panel rerun and a continuous-outcome (log-HOMA-IR) regressor; obesity-stratified MEHHP SHAP attributions were compared against the survey-weighted interaction. E-values. The survey-weighted logistic OR for the binary outcome was converted to an approximate risk ratio by the square-root approximation (appropriate for a common outcome), and the standardized continuous effect was converted through Cohen's d; E-values were computed for the point estimate and the confidence-interval limit nearest the null.

### Supplementary Note S3. Extended computational-toxicology methods and per-layer results

Methods detail. Compound identities were resolved in PubChem (CIDs 8343, 20393, 170295, 148386). Assay target annotations were mapped to gene symbols and harmonized to human orthologs (non-human symbols including esr1.L, esr2a/esr2b/esr2.L and the non-human locus LOC116160065 were collapsed into their human orthologs or removed); 929 unique assay records were resolved. Core targets required ≥2 active assay records and evidence in ≥3 of the 4 compounds, yielding 75 candidate genes (70 after symbol harmonization). Gene Ontology (Biological Process and Molecular Function, GO 2023) enrichment via Enrichr under its default background was added during revision as a complementary view (Table S31). Transcriptomic validation used the authors' published DESeq2 table for GSE293605 (human liver organoids treated with 100 μM MEHP vs vehicle, n=3 per group; the parallel 100 μM MBP arm was not analyzed because MBP, a DBP metabolite, lies outside the prioritized DEHP family); enrichment of differentially expressed core targets over the dataset-wide rate (background: all 25,070 genes annotated in GSE293605) was quantified by a hypergeometric test. A second public dataset, GSE160826 (HepG2 cells treated with 200 μM MEHP, with or without M1/M2 macrophage co-culture; n=3 per group), was used for qualitative replication and for quantitative review of its published MEHP-responsive PPAR-pathway gene table. In-vitro potency of DEHP and MEHP against core targets was retrieved from ChEMBL (quantitative IC50/Ki/AC50/potency endpoints, predominantly Tox21 qHTS confirmatory assays; MEHHP and MECPP have no curated records) and compared with the urinary MEHHP 75th percentile of the present sample (10.8 ng/mL ≈ 38.8 nM; MW 278.34 g/mol) as a margin-of-exposure anchor (Table S16). Liver cell-type localization of core targets was assessed in the Human Protein Atlas single-cell RNA consensus (10 liver cell types; per-gene nTPM averaged across clusters; one-sided Mann–Whitney enrichment versus all other protein-coding genes, Benjamini–Hochberg correction) (Table S18). The cis-MR screen retrieved the lead cis-eQTL of each core gene from GTEx v10 via the eQTL Catalogue (liver, n=261; whole blood, n=800) and computed Wald-ratio estimates against type 2 diabetes (FinnGen R12, 82,878 cases/403,489 controls) with Benjamini–Hochberg correction across 17 gene–tissue tests (Table S17), and against MAGIC European-ancestry fasting-insulin summary statistics (variants matched by rsID, 16 of 17 instruments recovered; Table S24); single-instrument estimates cannot exclude horizontal pleiotropy.

Per-layer results. The 830 compound–target pairs spanned 272 human genes after ortholog harmonization; 175 genes were shared by at least three compounds, and 70 core targets passed support thresholds. The top-ranked targets were ESR1 (140 supporting assays), AR (68), PPARG (60), ESR2 (40), and PXR (36). Enrichment identified WikiPathways 'Nuclear Receptors' (17 of 70 targets, $q=8.3\times10^{-5}$) and 'Nuclear Receptors in Lipid Metabolism and Toxicity' ($q=0.002$), with additional support for inflammatory response, cytochrome P450 oxidation, and the pregnane X receptor pathway; the nominally associated

AGE-RAGE pathway did not survive background-corrected FDR ($q=0.28$) and is therefore not emphasized. The Gene Ontology view independently recovered transcription-factor/nuclear-receptor DNA binding, steroid hydroxylase (CYP450) activity, and lipid-response biology, including estrogen response element binding (ESR1, ESR2, PGR, ESRRA, NR3C1, NR3C2; $q=4.2\times10^{-11}$). The direct-evidence sensitivity spectrum (DEHP and MEHP only) retained 85 genes including 17 nuclear receptors, indicating that the nuclear-receptor fingerprint does not depend on structural-analogue extrapolation. In the organoid dataset, 55 of the 70 core targets were annotated and 29 (53%) were differentially expressed at $padj<0.05$ (20 up-regulated, 9 down-regulated; hypergeometric OR=3.70, $p=2.0\times10^{-6}$); including the literature-seed set, 69 unique targets matched the organoid annotation, of which 35 were differentially expressed — the insulin-axis genes (INSR, IRS1, IRS2) belonged to the literature-seed set rather than the core target set. Differentially expressed nuclear receptors included PPARA (+0.87), PPARG (+0.86), PPARD (+1.10), THRB (+0.95), NR3C1 (+0.93), RARA (+0.72), NR1H3 (+0.63) and NR1H4 (+1.11); ESR1 and PXR (NR1I2) — top-ranked in the bioactivity spectrum — were not differentially expressed, indicating that bioactivity enrichment and transcriptional regulation capture complementary evidence layers. Curated in-vitro potencies of MEHP were 7.9–44.7 μM at PPARγ, 28.2–35.5 μM at PPARα, 14.1–39.8 μM at PXR, and 54.5–66.8 μM at NFE2L2; the most potent curated hit, glucocorticoid-receptor signaling (6.3–112 nM; margin of exposure ≈0.2–3), derives its lowest value from a single confirmatory replicate and warrants caution. Core-target expression localized to hepatocytes (median nTPM 15.1 vs 2.9 background, FDR=$1.7\times10^{-4}$) and Kupffer cells (7.5 vs 3.9, FDR=$5.5\times10^{-4}$), with no enrichment in lymphoid compartments. In the cis-MR screen, 16 core genes carried a strong lead cis-eQTL (all $F>16$); against FinnGen R12 type 2 diabetes, four tests survived FDR correction: higher genetically predicted NR4A2 (OR=0.89, 95% CI 0.84–0.95) and NR1H3 via the blood instrument (OR=0.93, 0.89–0.97) were protective, whereas the liver NR1H3 instrument predicted higher risk (OR=1.10, 1.03–1.17), as did liver TGFB1 (OR=1.04, 1.01–1.07) — the tissue-opposite NR1H3 estimates mirroring the metabolite-level directional heterogeneity. Against MAGIC fasting insulin, only liver NR3C2 survived FDR correction (Wald ratio +0.034, FDR=0.011), a signal that did not extend to type 2 diabetes (OR 0.99, $P=0.83$), while the four T2D-significant instruments showed no fasting-insulin association — consistent with cis instruments capturing long-term disease liability rather than steady-state insulin levels. In GSE160826, all five assayed core nuclear receptors (PPARA, PPARG, PPARD, RXRA, NR1H3) were MEHP-responsive, with macrophage-state-dependent directions (e.g., PPARD +0.26 in M1 vs −2.45 Z-score units in M2 co-culture), and canonical PPAR target genes (ACOX1, CPT1A, PLIN2, FABP4/5, SCD) were co-induced, confirming engagement of the PPAR/RXR/LXR module in a second experimental system.

### Supplementary Note S4. Extended discussion: mixture epidemiology and the obesity interaction

Directional cancellation. Pooling all 13 phthalate-family metabolites into one mixture yielded a null-to-inverse joint effect because positive signals from oxidative DEHP metabolites were canceled by inverse weights carried mainly by MCNP and the DINCH metabolite MHNCH. Two boundaries qualify this interpretation: the pooled-vs-resolved contrast did not reach two-sided significance ($p=0.056$, and smaller in the weighted version), and within-family directional weights are unstable under the extreme metabolite collinearity we observed (Table S26); the more robust feature is the marginal direction heterogeneity across weakly correlated metabolites. The toy simulation (Supplementary Note S1; Supplementary Fig. S5) reproduces both phenomena mechanistically: pooling directionally heterogeneous metabolites attenuates the joint estimate toward null, and within-family conditional weights flip sign in 28% of replicates at $r=0.97$ while the joint family estimate remains unbiased. Convergence with independent studies. Chen et al. found that only after resolving phthalate burden into latent LMW/HMW/DEHP factors did a significant DEHP–HOMA-IR association emerge (0.094 log-unit per IQR) [8] — a magnitude essentially identical to the interquartile MEHHP contrast implied by our own estimate ($\beta=0.055$ per log-unit × survey-weighted IQR of log-MEHHP ≈ 0.077 log-HOMA-IR) — and Webb et al. reported that a WQS mixture dominated by mono(2-ethyl-5-hydroxyhexyl) terephthalate was positively associated with HOMA-IR [9]. Notably, the dominant signals across these studies implicate hydrolytic and oxidative metabolites rather than parent compounds as the biologically active species; our analysis resolves this pattern to the single-metabolite level for MEHHP in a nationally representative population, and MEHHP is the immediate downstream oxidative metabolite of the MEHP used in the organoid experiments of Liu et al. [12], forming a coherent chain from exposure to oxidative metabolism to hepatic glucose dysregulation to population-level insulin resistance. Obesity interaction. The concentration of the MEHHP association in non-obese adults admits a masking interpretation: where adiposity-driven inflammation and lipotoxicity already dominate insulin resistance pathophysiology, the marginal contribution of phthalate exposure becomes undetectable, whereas in non-obese adults — with fewer competing causes — the environmental signal surfaces. Alternatively, non-obese individuals may be genuinely more susceptible, lacking the metabolic buffering that adipose expansion provides; the masking and susceptibility interpretations cannot be separated cross-sectionally, and prospective studies should test whether the MEHHP–insulin-resistance association attenuates with weight gain. Residual dietary confounding cannot be excluded either: diet is both a primary source of phthalate exposure and a driver of adiposity, and may therefore differ across obesity strata; the interaction should accordingly be interpreted as hypothesis-generating until replicated prospectively.

### Supplementary Note S5. Extended limitations

Detection and imputation. Eight analytes had detection rates below 70%; sensitivity analyses modeling them as detected/undetected (Table S3) and regression-on-order-statistics multiple imputation ($m=20$; MEHHP positive-control estimate essentially unchanged at $\beta=0.047$, $p=0.002$; Table S13) yielded no positive association for any low-detection analyte; low-detection analytes warrant cautious interpretation, and inverse associations (e.g., ethyl paraben) are reported descriptively rather than as protective effects. Mixture inference. The DEHP-subset mixture estimate had a confidence interval crossing zero and requires confirmation in prospective cohorts; the paired $\Delta\psi$ test likewise did not reach two-sided significance ($p=0.056$; smaller in the weighted version), and conditional directional weights within the highly correlated DEHP family ($r$ up to 0.97) are subject to sign instability, so we interpret only between-family direction contrasts as robust. Quantile g-computation was fitted without survey weights, so the mixture contrasts are within-sample estimates that may not generalize to the US population distribution; likewise, the machine-learning layer was unweighted and within-sample, bounding individual-level predictive claims rather than estimating population risk. Replication scope. The independent-cycle replication (Table S19) mitigates concerns that the single-exposure MEHHP association is period- or analytic-sample-specific, although replication within the same national survey — with shared laboratory methods and exposure trends — does not substitute for confirmation in independent cohorts with different exposure profiles. Mechanistic layers. The target spectrum derives from in vitro high-throughput assays whose tested concentrations exceed typical human exposure; 45.5% of compound–target records relied on structural-analogue extrapolation for the two metabolites lacking direct assay data; in addition, the pathway-enrichment background comprised assay-covered genes (n=272), whose composition favors assay-targeted classes such as nuclear receptors — the direct-evidence sensitivity spectrum and the independent literature-seed recovery mitigate, but do not eliminate, this background-composition bias. Transcriptomic validation draws on two public datasets — one quantitative (GSE293605 organoids) and one qualitative (GSE160826 HepG2) — each with three replicates per group, and both used MEHP (the hydrolytic precursor of MEHHP) rather than MEHHP itself; these layers are therefore supportive, not confirmatory. The margin-of-exposure comparison relies on urinary metabolite levels, which underestimate target-tissue dose and ignore protein binding, whereas qHTS potencies come from engineered reporter systems (Table S16). The cis-MR screen uses single lead instruments and cannot exclude horizontal pleiotropy or linkage confounding [50]; the tissue-opposite NR1H3 estimates should be read as context dependence, not a definitive causal direction (Tables S17, S24). Finally, residual confounding (diet, co-exposures not in the panel) and multiple comparisons remain possible despite FDR control; the E-value analysis (Table S21) quantifies the former — confounding of at least 1.36-fold on the risk-ratio scale, beyond all measured covariates, would be required to explain away the continuous MEHHP association.

Supplementary Figure S1

Participant flow and analytic framework: 39,156 screened NHANES 2011–2018 participants yielding 2,254 non-diabetic adults, with the four-tier analytic framework (see main text Methods).

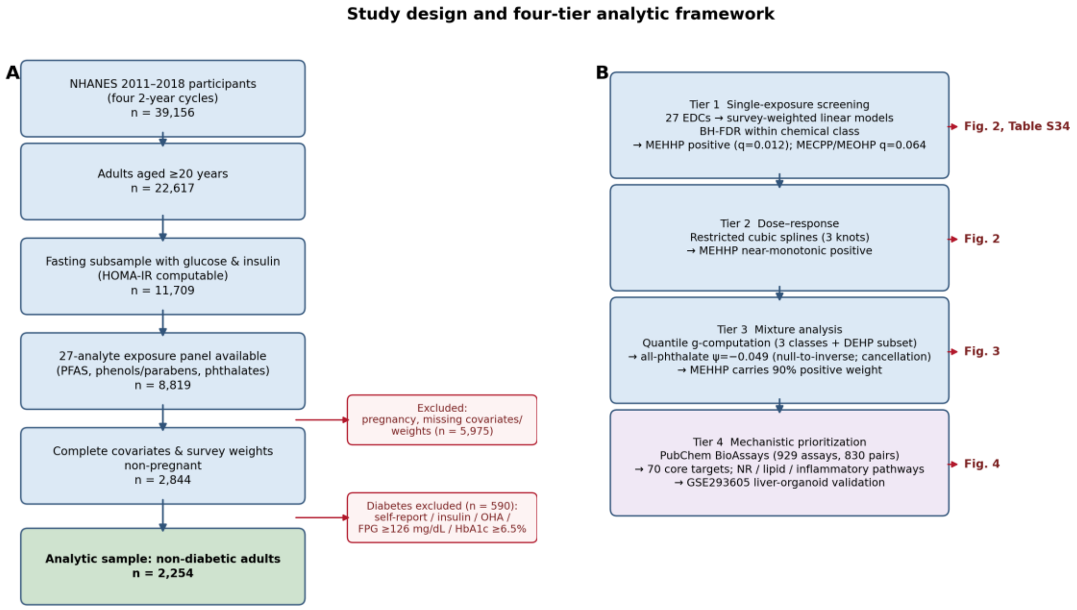

### Supplementary Figure S2

Subgroup associations of MEHHP with log HOMA-IR (forest plot; see main text Figure Legends).

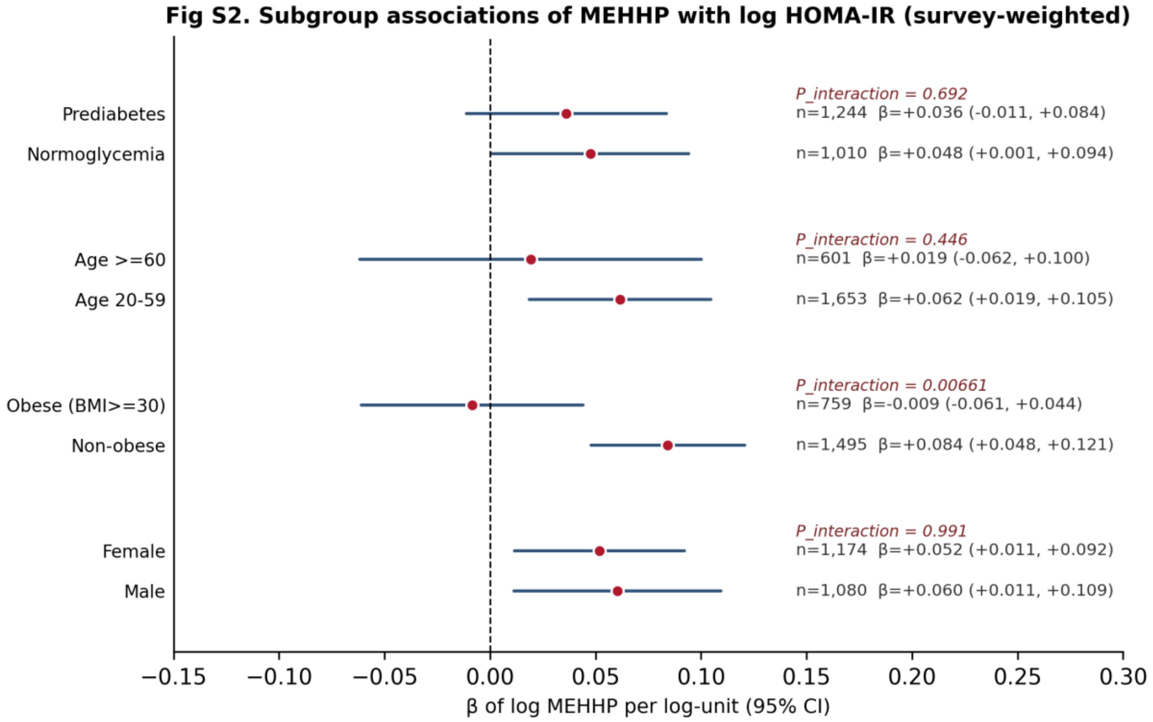

### Supplementary Figure S3

LightGBM nested cross-validation (n = 2,134, prevalence 39.3%); out-of-fold discrimination: AUC 0.766 for the full model versus 0.771 for covariates only (ΔAUC −0.005; Table S20). A: top-15 features by aggregated out-of-fold TreeSHAP (red = EDC exposures, gray = covariates). B: calibration curves on out-of-fold predictions for the full model versus covariates only. C: decision curve analysis (net benefit across threshold probabilities).

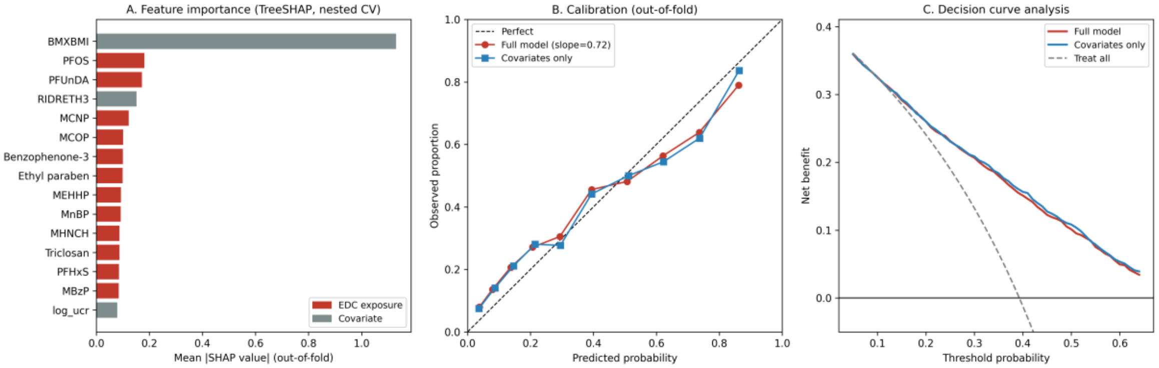

### Supplementary Figure S4

A: per-sample TreeSHAP attribution of MEHHP versus log urinary MEHHP, colored by obesity status (blue: BMI < 30; red: BMI ≥ 30). B: mean absolute MEHHP attribution by obesity stratum — 32% larger in non-obese participants, independently mirroring the survey-weighted obesity interaction (§3.6).

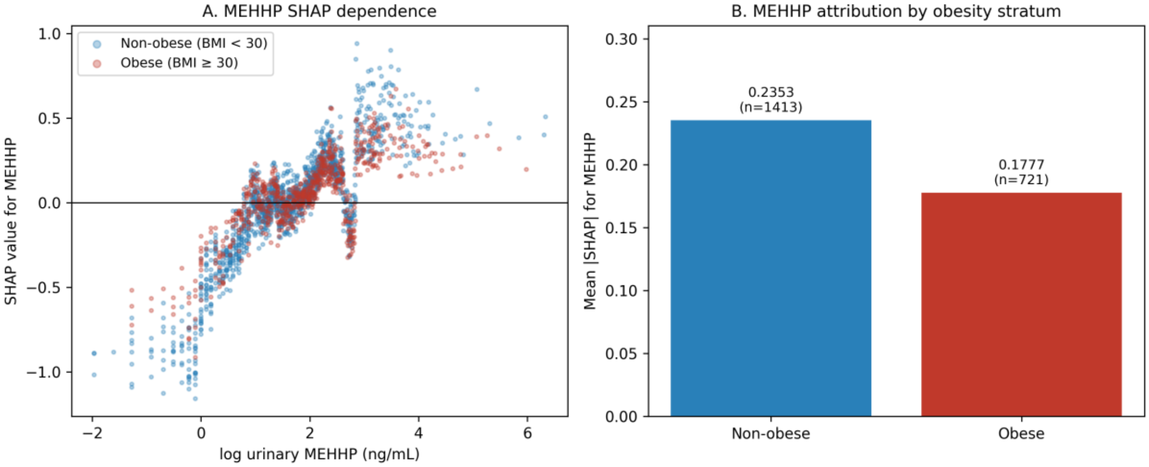

### Supplementary Figure S5

Toy simulation of directional cancellation and conditional-weight instability (Supplementary Note S1). A: effect estimates by exposure-index construction (mean ± SD over 200 replicates). B: distribution of the conditional coefficient of Z2 across Z1–Z2 correlations; percentage of sign-flipped replicates annotated.

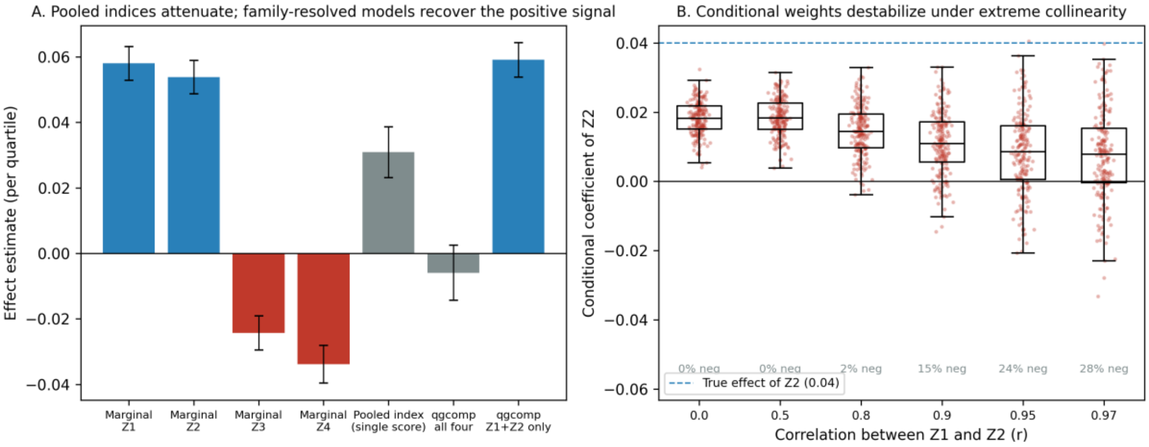

*All epidemiological estimates are survey-weighted final versions (R 4.5.2, survey package; qgcomp B=1000 bootstrap).*

**Table S34. Detection rates and single-exposure associations of 27 EDCs with log-HOMA-IR.**

* DEHP metabolite. † Detection rate <70% (also modeled as detected/undetected in sensitivity analyses). MHNCH detection derived from the $LOD/\sqrt{2}$ imputation plateau (LLOD=0.4 ng/mL). β per 1-unit increase in log-transformed exposure; survey-weighted estimates adjusted for age, sex, race/ethnicity, PIR, education, BMI, log urinary creatinine, survey cycle. FDR q within chemical class (BH).

| Class | Analyte | Detection % | β (95% CI) | p | FDR q |
| --- | --- | --- | --- | --- | --- |
| PHTHALATE | MEHHP | 99.4 | +0.055 (+0.025, +0.086) | <0.001 | 0.012 |
| PHTHALATE | MCNP | 98.0 | −0.042 (−0.081, −0.003) | 0.041 | 0.106 |
| PHTHALATE | MECPP | 99.8 | +0.039 (+0.009, +0.070) | 0.016 | 0.064 |
| PHTHALATE | MEP | 99.7 | −0.031 (−0.050, −0.011) | 0.004 | 0.023 |
| PHTHALATE | MEOHP | 99.4 | +0.041 (+0.008, +0.075) | 0.020 | 0.064 |
| PHTHALATE | MINP | 30.9 | +0.030 (−0.007, +0.067) | 0.121 | 0.263 |
| PHTHALATE | MEHP | 59.0 | +0.023 (−0.022, +0.068) | 0.326 | 0.471 |
| PHTHALATE | MnBP | 98.0 | +0.021 (−0.013, +0.054) | 0.232 | 0.383 |
| PHTHALATE | MHNCH | 40.2 | +0.033 (−0.021, +0.086) | 0.236 | 0.383 |
| PHTHALATE | MBzP | 97.0 | +0.016 (−0.019, +0.050) | 0.379 | 0.493 |
| PHTHALATE | MiBP | 98.0 | +0.001 (−0.040, +0.042) | 0.969 | 0.969 |
| PHTHALATE | MCPP | 87.0 | +0.003 (−0.026, +0.032) | 0.851 | 0.969 |
| PHTHALATE | MCOP | 99.7 | +0.001 (−0.029, +0.030) | 0.968 | 0.969 |
| PHENOL_PARABEN | Ethyl paraben | 51.5 | −0.038 (−0.058, −0.019) | <0.001 | 0.002 |
| PHENOL_PARABEN | Benzophenone-3 | 97.2 | −0.027 (−0.047, | 0.010 | 0.023 |

| Class | Analyte | Detection % | β (95% CI) | p | FDR q |
|---|---|---|---|---|---|
| | | | −0.007) | | |
| PHENOL_PARABEN | Methyl paraben | 98.8 | −0.028 (−0.046, −0.009) | 0.005 | 0.018 |
| PHENOL_PARABEN | Propyl paraben | 97.0 | −0.017 (−0.035, +0.001) | 0.068 | 0.110 |
| PHENOL_PARABEN | Butyl paraben | 27.9 | −0.026 (−0.055, +0.002) | 0.079 | 0.110 |
| PHENOL_PARABEN | Triclosan | 66.2 | −0.004 (−0.020, +0.011) | 0.599 | 0.699 |
| PHENOL_PARABEN | Bisphenol A (BPA) | 92.1 | +0.006 (−0.030, +0.043) | 0.746 | 0.746 |
| PFAS | PFDA | 80.7 | −0.067 (−0.111, −0.024) | 0.004 | 0.017 |
| PFAS | PFUnDA | 55.6 | −0.071 (−0.121, −0.022) | 0.007 | 0.017 |
| PFAS | PFHxS | 99.0 | −0.029 (−0.076, +0.019) | 0.246 | 0.307 |
| PFAS | PFNA | 97.3 | −0.041 (−0.091, +0.009) | 0.111 | 0.186 |
| PFAS | Me-PFOSA-AcOH | 48.1 | +0.008 (−0.035, +0.051) | 0.711 | 0.711 |

### Table S35. Explicit grading of the evidence layers.

Grades reflect the strength of inference each layer supports, as discussed in the Discussion.

| Evidence layer | Grade | Key caveat |
|---|---|---|
| Population association (MEHHP–HOMA-IR) | Moderate | Cross-sectional design; single spot-urine exposure measurement |
| Mixture prioritization ($\Delta\psi$; qgcomp directional weights) | Suggestive | Confidence interval crosses zero ($\Delta\psi$ two-sided $p=0.056$); primary qgcomp unweighted; within-family weights collinearity-unstable |
| Target spectrum (Tox21/ToxCast experimental bioactivity) | Hypothesis-generating | In vitro concentrations exceed typical human exposure; 45.5% analogue-supported records |
| Organoid transcriptomic validation (GSE293605) | Supportive, compound-mismatched | MEHP exposure (MEHHP precursor), not MEHHP itself; n=3 per group |
| Second transcriptome, qualitative (GSE160826 HepG2, 200 μM MEHP [32]) | Supportive, qualitative | All five assayed core nuclear receptors MEHP-responsive; directions macrophage-state-dependent |
| Potency–exposure margin (ChEMBL/Tox21; Table S16) | Bounding context | qHTS reporter potencies vs urinary metabolite proxy; tissue dose and protein binding unaccounted |
| Liver cell-type localization (HPA single-cell; Table S18) | Supportive | Consensus nTPM across datasets; enrichment is relative, not absolute abundance |
| Target-level cis-MR (GTEx v10 → FinnGen R12 T2D + MAGIC fasting insulin; Tables S17, S24) | Exploratory prioritization | Single lead instruments; horizontal pleiotropy cannot be excluded; tissue-opposite NR1H3 estimates; NR3C2 FI-specific signal |
| Cross-cycle replication (NHANES 2005–2010; Table S19) | Moderate | Same national survey and laboratory methods; temporal replication, not an independent cohort |
| Cross-method triangulation layer (qgcomp weights + TreeSHAP + BKMR PIP + simulation; Tables S20–S23, S32, Note S1) | Triangulating (family-level); not predictive | Unweighted, within-sample; ΔAUC upper bound excludes a ≥0.01 clinically meaningful gain; three method families plus the toy simulation converge on the within-DEHP-family rank of MEHHP |

| Evidence layer | Grade | Key caveat |
|---|---|---|
| | | and the non-obese concentration |

#### Table S36. DEHP-family exposure prioritization summary.

*Single-exposure β per log-unit (survey-weighted); RCS dose–response P values from restricted cubic splines; directional weights from unweighted quantile g-computation (B=1,000). † Detection <70%.*

| NHANES variable | Metabolite | Single-exposure β (95% CI) | FDR q | RCS dose–response | qgcomp directional weight (DEHP subset) | Detection | Experimental target spectrum | Priority |
|---|---|---|---|---|---|---|---|---|
| URXMHH | MEHHP (DEHP oxidative metabolite) | +0.055 (+0.025, +0.086) | 0.012 | P_overall=0.002, P_nonlinear=0.56 | Positive 0.896 | 99.4% | 171 targets; top-ranked ESR1/AR/PPARG | 1 (primary driver) |
| URXECP | MECPP (DEHP oxidative metabolite) | +0.039 (+0.009, +0.069) | 0.064 | P_overall=0.034, P_nonlinear=0.42 | Positive 0.104 | 99.8% | 207 targets | 2 (supportive) |
| URXMOH | MEOHP (DEHP oxidative metabolite) | +0.041 (+0.008, +0.075) | 0.064 | P_overall=0.047, P_nonlinear=0.77 | Negative 0.460 | 99.4% | Covered via DEHP/analogues | 3 (sensitivity only) |
| URXMHP | MEHP (DEHP hydrolytic metabolite) | +0.023 (−0.022, +0.068) | 0.471 | P_overall=0.13, P_nonlinear=0.059 | Negative 0.540 | 59.0% † | 210 targets | 4 (sensitivity only) |
| URXEPB | Ethyl paraben (reference exposure) | −0.038 (−0.058, −0.019) | 0.002 | — | — | 51.5% † | — | 5 (inverse reference; not interpreted as protective) |

#### Table S37. Survey-weighted exposure trends across the four NHANES cycles (2011–2018) in the analytic sample.

| Analyte | 2011–2012 GM | 2013–2014 GM | 2015–2016 GM | 2017–2018 GM | Trend β per cycle (95% CI) | P_trend | Δ% (first→last) |
|---|---|---|---|---|---|---|---|
| MEHHP | 7.59 | 5.34 | 4.61 | 4.57 | −0.166 (−0.225, −0.106) | $8.1×10^{-7}$ | −39.9% |
| MEOHP | 5.04 | 3.50 | 2.94 | 3.00 | −0.170 (−0.225, −0.116) | $7.9×10^{-8}$ | −40.4% |
| MECPP | 13.27 | 8.95 | 7.53 | 7.26 | −0.196 (−0.246, −0.147) | $8.9×10^{-11}$ | −45.3% |
| MEHP* | 1.28 | 1.12 | 1.10 | 1.03 | −0.067 (−0.111, −0.023) | .004 | −19.7% |
| MCNP | 2.73 | 2.77 | 1.61 | 1.40 | −0.257 (−0.332, | $4.6×10^{-9}$ | −48.7% |

| | | | | | | | |
|---|---|---|---|---|---|---|---|
| | | | | | −0.183) | | |
| MHNCH† | 0.33 | 0.36 | 0.66 | 0.84 | +0.344 (+0.303, +0.385) | $2.9×10^{-24}$ | +154.0% |
| MEP | 40.09 | 34.36 | 35.71 | 29.28 | −0.090 (−0.169, −0.010) | .031 | −27.0% |
| MnBP | 7.62 | 8.31 | 8.59 | 8.96 | +0.052 (−0.012, +0.115) | .117 | +17.5% |
| ΣDEHP molar sum (nmol/L)‡ | 93.77 | 65.71 | 56.05 | 54.95 | −0.174 (−0.225, −0.124) | $6.2×10^{-9}$ | −41.4% |

Survey-weighted geometric means (GMs) with design-based Taylor-linearized standard errors (strata, PSU; constructed eight-year subsample weights, two-year weights ÷ 4) in the analytic sample of non-diabetic fasting adults (n = 2,236 with non-missing phthalate measurements). Trend β is the survey-weighted linear regression coefficient of log-concentration on survey cycle (continuous, 1–4); P_trend from a design-based t-test. Units are ng/mL except where noted. Values below the limit of detection were imputed as $LOD/\sqrt{2}$ by the CDC. Trends describe this analytic sample and are not extrapolated to the full US population. * Detection 59.0%. † Monocarboxy-isononyl cyclohexane-1,2-dicarboxylate, a DINCH (substitute-plasticizer) metabolite; detection 40.2%. ‡ Molar sum of MEHP, MEHHP, MEOHP, and MECPP. For MHNCH (detection 40.2%), a substantial fraction of values are $LOD/\sqrt{2}$ substitutions and the magnitude of its upward trend should be interpreted with caution.
